# Personal adversity, not area environment, tracks biological aging across the United States

**DOI:** 10.64898/2026.12.04.26369678

**Authors:** Kai Michael Schubert, Miranda Stattmann, Katharina Schuler, Carolina Ferreira-Atuesta, Maria Pagiantza, Peter Westarp, Anton Schmick, Luisa Delazer, Nicholas Fearns, Matthias J. Koepp, Marian Galovic

**Affiliations:** Department of Neurology, Clinical Neuroscience Center, University Hospital and University of Zurich, Zurich, Switzerland; Research Department of Epilepsy, UCL Queen Square Institute of Neurology, University College London, London, United Kingdom; Institute of Emergency Medicine, University Hospital Zurich, Zurich, Switzerland; Department of Neurology, Medical University of Innsbruck, Innsbruck, Austria; Department of Neurology, LMU University Hospital, Ludwig-Maximilians-Universität München, Munich, Germany

## Abstract

Where people live is thought to shape how fast they age, but area exposures are hard to separate from regional differences and have rarely been compared with personal circumstances in the same people. Here we linked 166,990 participants of the US All of Us Research Program to area-level environmental and social indicators and estimated biological age from routine blood tests and plasma proteins. Once we accounted for differences between states and laboratories, all seven area exposures had associations near zero. By contrast, food insecurity, low income and education, smoking and depressive symptoms had associations several times larger that replicated in a held-out region. Each standard-deviation increase in psychosocial adversity was associated with a 24% higher hazard of incident dementia. At a regional scale, biological aging was associated with personal circumstances rather than with area environment. Addressing personal adversity might do more to slow biological aging than area-based targeting.

---

Age is the greatest risk factor for most chronic diseases, including dementia and stroke, so slowing biological aging could delay many of them at once^1^. People of the same chronological age differ in how far they have aged biologically. Aging clocks estimate this biological age from many types of data, including routine blood tests^2–5^, plasma proteins^6^ and the proteins of single organs and cell types^7,8^, and an older biological age predicts disease and death. Biological age is also not fixed: it can rise with severe stress and fall again with recovery^9^. Knowing what accelerates it would therefore show where prevention could act.

Both where people live and what they live through have been linked to biological age. Older biological age has been associated with neighborhood deprivation^10^, area social vulnerability^11^, air pollution^12^ and long-term heat^13^, and a recent review concluded that blood-chemistry clocks are most consistently associated with air pollution^14^. Social disadvantage and smoking have been associated with older proteomic organ ages^15,16^, and unfavorable social determinants with older KDM and PhenoAge^17^. Area exposures, however, are hard to separate from the region itself. Air pollution, heat and social vulnerability differ mostly between regions. So do laboratory assays, health systems and the people who join cohorts, and any regional difference can therefore be mistaken for an effect of the environment^18,19^.

Studies that addressed these problems have mostly found small or no area effects. In UK Biobank, pollution and green space were associated with mortality but not with proteomic age, whereas 25 mostly personal and household exposures, together with small-area deprivation, were associated with both^20^. In US insurance claims, ZIP-code socioeconomic status, air quality and temperature each explained on average 0.2% or less of the variance of 560 phenotypes, against 8.8% for the environment shared by twins and siblings^21^. A meta-analysis of air pollution and epigenetic clocks found no consistent association^22^. The association of air pollution with dementia depended on how dementia was diagnosed^23^, and a large study of wildfire smoke and dementia was retracted and replaced after a coding error^24,25^.

What remains unclear is how area and personal exposures compare. They have mostly been studied separately, in different cohorts and on different scales. It is therefore not known how much of the link between disadvantage and biological aging is attributable to the place and how much to the person. The distinction is important for prevention. Areas can be targeted through pollution control or area-based funding, and people by asking about food insecurity, financial strain or smoking.

Here we compared area environment and personal circumstances as correlates of biological age across the United States. We used the All of Us Research Program, which links its diverse participants to environmental, social and climate indicators of the places where they live^26^. We related both kinds of exposure to blood-chemistry and proteomic clocks, to attention and to incident dementia and stroke. Participants were compared across the country after accounting for differences between states and between the laboratories that measured their blood. We expected greater environmental burden of the home area to be associated with older biological age.

## Results

### Study population and regional variation

Of 189,300 adults aged 18–89 years with a routine blood panel suitable for PhenoAge, 166,990 (88.2%) lived in an area linked to All of Us environmental data (**Fig. 1a,b** and **Table 1**). Their mean age was 53.8 years and 61.7% were women. Of these participants, 63.7% identified as non-Hispanic White, 16.1% as Hispanic, 12.1% as non-Hispanic Black and 2.7% as non-Hispanic Asian. Proteomic clocks (Olink) were available for 7,400 linked participants.

**Fig. 1.**
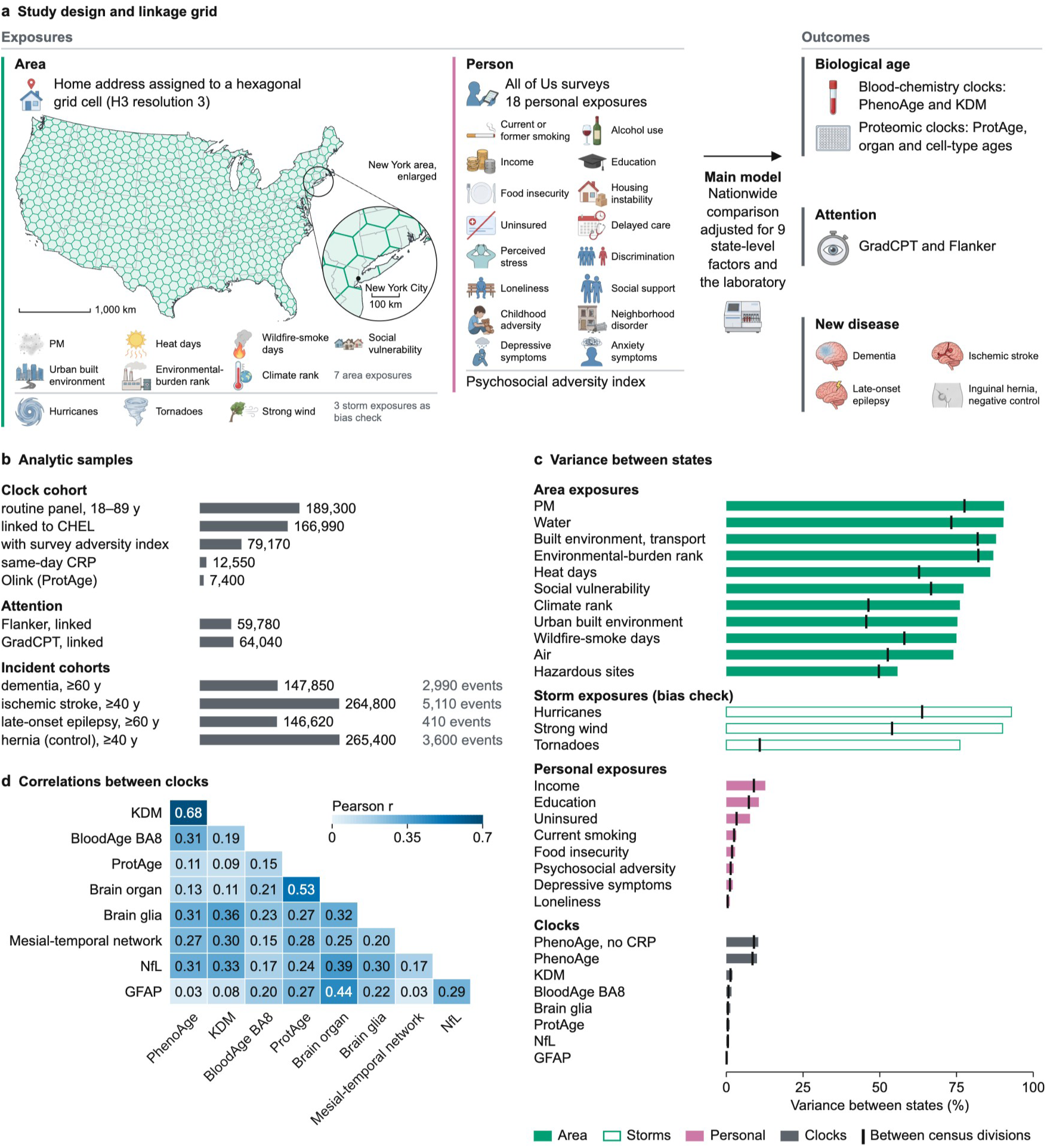
Study design, samples and regional variation of exposures and clocks. **a**, Design: area exposures from the CLAD Hexagonal Environmental Linkage (CHEL) and personal exposures from the All of Us surveys, related to blood-chemistry and proteomic clocks, attention and new disease. The map shows the linkage grid (H3 resolution 3) over the contiguous United States, drawn to scale on an Albers equal-area projection, with the New York area enlarged (dot, New York City). Cells are clipped at the coastline and the national border. The map shows the grid only and no participant data. State boundaries are from the cartographic boundary files of the U.S. Census Bureau (1:5,000,000, 2023). The 18 personal exposures appear as 16 pictograms, because current and former smoking share one, as do social and physical neighborhood disorder. Created in BioRender. Schubert, K. (2026). Storm exposures serve as a bias check and inguinal hernia as a negative-control outcome. The main model is nationwide, with nine state-level factors and fixed effects for the health-care organization. Within-state and regional models are secondary. **b**, Analytic samples and, for the incident cohorts, events (counts rounded to 10). **c**, Share of person-weighted variance between states (bars) and between Census divisions (black ticks), for area exposures (green), storm exposures (open), personal exposures (pink) and clocks (gray). **d**, Pearson correlations between clock accelerations, in all participants with both values. Darker shading, stronger correlation. CHEL, CLAD Hexagonal Environmental Linkage; GradCPT, gradual-onset continuous performance task; KDM, Klemera–Doubal method; NfL, neurofilament light; GFAP, glial fibrillary acidic protein; PM, fine particulate matter; ProtAge, proteomic age.

**Table 1.** Participant characteristics of the analytic samples.

| **Characteristic** | **Clock cohort** | **With adversity index** | **Cached-clock frame** | **GradCPT** | **Dementia cohort** | **Stroke cohort** |
|---|---|---|---|---|---|---|
| Participants, n | 166,990 | 79,670 | 17,630 | 64,040 | 147,850 | 264,800 |
| Age, years, mean (s.d.) | 53.8 (16.3) | 55.3 (15.7) | 51.3 (16.7) | 59.5 (15.8) | 70.0 (6.5) | 61.1 (11.4) |
| Female, n (%) | 102,990 (61.7) | 50,560 (63.5) | 10,320 (58.5) | 43,370 (67.7) | 81,090 (54.8) | 158,100 (59.7) |
| **Race and ethnicity, n (%)** |  |  |  |  |  |  |
| Non-Hispanic White | 106,300 (63.7) | 60,680 (76.2) | 8,760 (49.7) | 52,180 (81.5) | 107,470 (72.7) | 169,630 (64.1) |
| Non-Hispanic Black | 20,260 (12.1) | 5,770 (7.2) | 1,800 (10.2) | 2,960 (4.6) | 17,600 (11.9) | 41,100 (15.5) |
| Hispanic | 26,880 (16.1) | 7,450 (9.4) | 2,740 (15.5) | 4,410 (6.9) | 13,210 (8.9) | 35,040 (13.2) |
| Non-Hispanic Asian | 4,520 (2.7) | 1,910 (2.4) | 2,440 (13.8) | 1,730 (2.7) | 2,600 (1.8) | 6,310 (2.4) |
| Other or unknown | 9,020 (5.4) | 3,850 (4.8) | 1,890 (10.7) | 2,760 (4.3) | 6,960 (4.7) | 12,730 (4.8) |
| **Education, n (%)** |  |  |  |  |  |  |
| High school or less | 36,620 (21.9) | 9,460 (11.9) | 3,250 (18.4) | 4,860 (7.6) | 27,300 (18.5) | 59,200 (22.4) |
| Some college | 45,370 (27.2) | 20,370 (25.6) | 4,090 (23.2) | 14,620 (22.8) | 37,110 (25.1) | 67,540 (25.5) |
| College degree or more | 82,020 (49.1) | 48,900 (61.4) | 9,900 (56.2) | 43,950 (68.6) | 80,560 (54.5) | 132,490 (50.0) |
| Missing | 2,970 (1.8) | 940 (1.2) | 390 (2.2) | 610 (1.0) | 2,880 (1.9) | 5,580 (2.1) |
| **Household income, n (%)** |  |  |  |  |  |  |
| < US\$35,000 | 43,540 (26.1) | 15,260 (19.2) | 4,360 (24.7) | 9,670 (15.1) | 31,580 (21.4) | 65,490 (24.7) |
| US\$35,000–99,999 | 49,460 (29.6) | 27,900 (35.0) | 5,120 (29.0) | 24,120 (37.7) | 48,320 (32.7) | 75,690 (28.6) |
| ≥ US\$100,000 | 43,490 (26.0) | 28,100 (35.3) | 5,160 (29.3) | 25,300 (39.5) | 40,380 (27.3) | 75,610 (28.6) |
| Missing | 30,490 (18.3) | 8,410 (10.6) | 2,990 (17.0) | 4,950 (7.7) | 27,580 (18.7) | 48,010 (18.1) |
| Uninsured, n (%) | 5,440 (3.3) | 1,640 (2.1) | 740 (4.2) | 1,100 (1.7) | 2,460 (1.7) | 9,600 (3.6) |
| **Smoking, n (%)** |  |  |  |  |  |  |
| Current | 19,360 (11.6) | 5,930 (7.4) | 1,850 (10.5) | 3,700 (5.8) | 11,800 (8.0) | 33,130 (12.5) |
| Former | 46,800 (28.0) | 25,000 (31.4) | 4,380 (24.8) | 19,650 (30.7) | 53,150 (35.9) | 77,370 (29.2) |
| Never | 94,730 (56.7) | 47,360 (59.4) | 10,840 (61.5) | 39,600 (61.8) | 77,770 (52.6) | 144,360 (54.5) |
| **Census region, n (%)** |  |  |  |  |  |  |
| Northeast | 55,310 (33.1) | 26,960 (33.8) | 5,950 (33.7) | 16,260 (25.4) | 41,660 (28.2) | 71,270 (26.9) |
| Midwest | 28,750 (17.2) | 19,120 (24.0) | 3,760 (21.3) | 21,390 (33.4) | 41,680 (28.2) | 72,570 (27.4) |
| South | 26,160 (15.7) | – | – | 12,890 (20.1) | 23,210 (15.7) | 47,140 (17.8) |
| West | 56,700 (34.0) | 19,760 (24.8) | 4,430 (25.1) | 13,330 (20.8) | 41,240 (27.9) | 73,700 (27.8) |
| Any major chronic disease, n (%) | 61,100 (36.6) | 27,500 (34.5) | 4,820 (27.3) | 16,860 (26.3) |  |  |
| Body-mass index, kg/m<sup>2</sup>, mean (s.d.) | 30.1 (7.5) | 29.8 (7.2) | 29.4 (7.0) | 29.0 (6.9) | 29.0 (6.3) | 29.8 (7.1) |
| PhenoAge acceleration, years, mean (s.d.) | −0.40 (12.3) | −2.71 (9.69) |  |  |  |  |

CHEL, CLAD Hexagonal Environmental Linkage; GradCPT, gradual-onset continuous performance task; s.d., standard deviation. Clock cohort: adults aged 18–89 years with a routine complete PhenoAge panel, linked to a CHEL cell. With adversity index: the part of the clock cohort with the psychosocial adversity index. Cached-clock frame: participants with BloodAge or Olink clocks (each Olink clock about 7,000–7,500). GradCPT: quality-controlled sitting. Dementia cohort: aged ≥ 60 years at enrollment; stroke cohort: aged ≥ 40 years. Major chronic disease: chronic kidney disease, diabetes, heart failure, chronic obstructive pulmonary disease, cancer, stroke or dementia before the reference date (not defined for the incident cohorts). Counts rounded to 10; percentages from rounded counts; dashes, withheld under the All of Us dissemination policy; blank, not applicable. In two samples the South is withheld so that a count of 1–20 participants with unknown region cannot be derived from the column total (complementary suppression). All samples, including Flanker, late-onset epilepsy and hernia cohorts, in Supplementary Table 38.

Area exposures and personal circumstances varied on different scales. Because area exposures were assigned to large areas, most of their variance lay between states, from 77% for social vulnerability to 91% for fine particulate matter (PM). For personal exposures such as income, smoking or food insecurity, the share was 1–13% (**Fig. 1c** and **Supplementary Table 1**). Among the clocks, acceleration of the blood-chemistry clock PhenoAge had the largest regional component. PhenoAge and the Klemera–Doubal method (KDM), which share several blood markers, were correlated (r = 0.68), but both were only weakly correlated with proteomic age (ProtAge; r = 0.11 and 0.09). Blood-chemistry and proteomic clocks therefore capture partly different aspects of aging (**Fig. 1d**).

Much of the regional component of PhenoAge reflected the laboratory rather than the area. The health-care organizations that processed the blood differ both in their assays and in the patients they serve. Of the variance of PhenoAge in years, 4.8% lay between states and 5.7% between the 69 participating laboratories. Only 0.2% remained between states served by the same laboratory (**Fig. 2a** and **Supplementary Table 2**). The laboratory thus explained more of this variance than the state. Without accounting for states and laboratories, national comparisons gave implausible results. Greater environmental burden (−0.25 standard deviations (s.d.) per national s.d. of the exposure) and more frequent hurricanes (−0.11) were associated with younger PhenoAge (**Fig. 2b** and **Extended Data Fig. 1a**). In our main model, we therefore compared participants across the country with adjustment for nine state-level factors and for the laboratory (Methods). In this model, none of the three storm exposures (hurricane, tornado and strong-wind frequency) was associated with PhenoAge after Holm adjustment. For hurricane frequency, the estimate was 0.006 (95% CI −0.018 to 0.030; **Fig. 2b**, **Extended Data Fig. 1a** and **Supplementary Table 3**). Without the Holm adjustment, the interval for strong-wind frequency excluded zero (0.024, 0.004–0.044). No association was expected, because storm frequency is unlikely to have a chronic effect on blood chemistry.

**Fig. 2.**
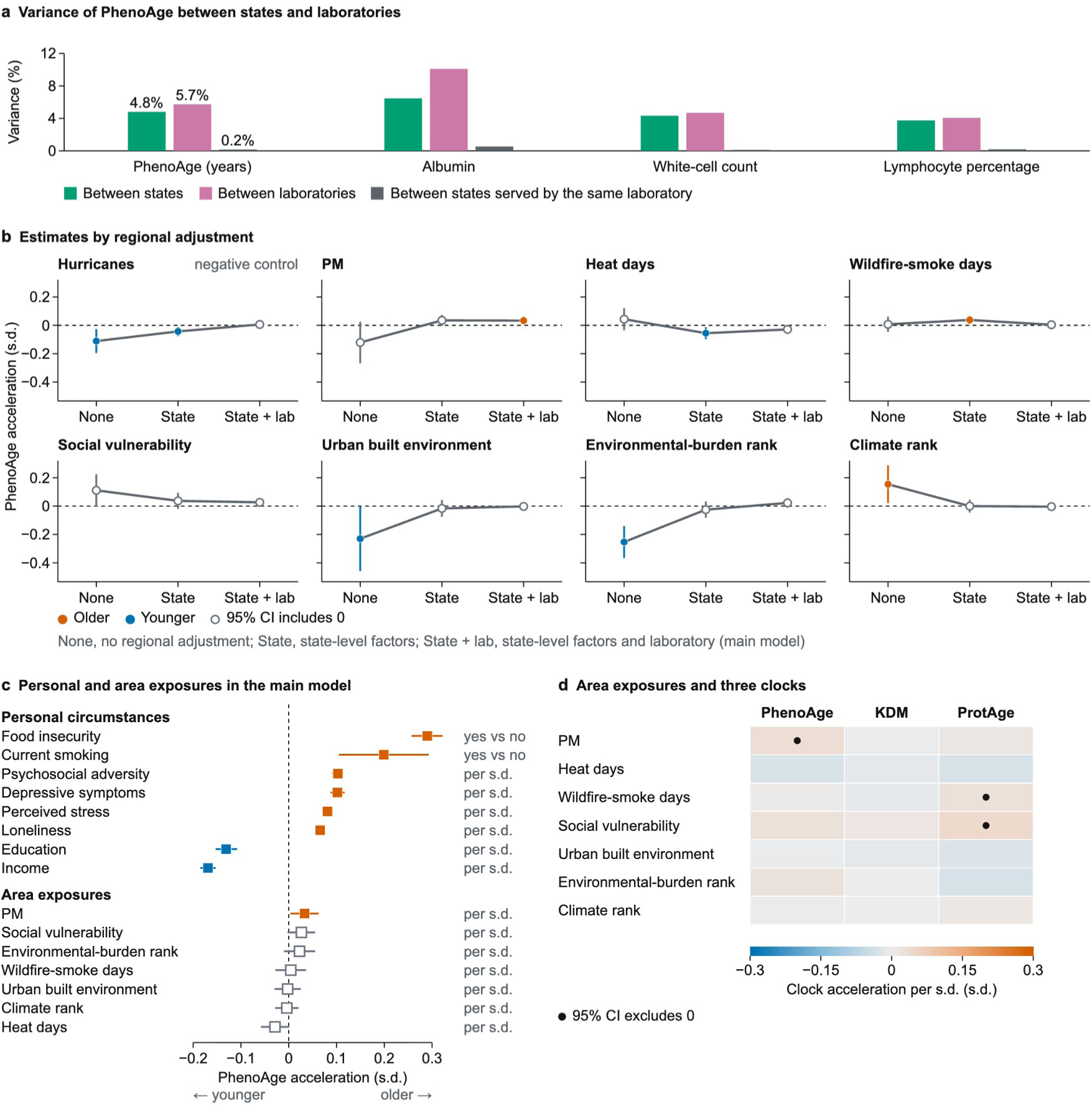
The laboratory, regional adjustment and area exposures in the nationwide main model. **a**, Share of the variance of PhenoAge (years) and of its three most regional markers that lies between states (green), between the 69 laboratories (health-care organizations) that measured the blood (pink) and between states served by the same laboratory (gray). **b**, PhenoAge acceleration (rank-normal s.d. per national s.d. of the exposure) for hurricane frequency and the seven area exposures without regional adjustment (None), with nine state-level factors (State) and with the state-level factors and the laboratory (State + lab, the main model). Hurricane frequency, a storm exposure, serves as a negative-control exposure. Filled, 95% CI excludes 0 (vermillion, older; blue, younger). **c**, Associations of personal circumstances and area exposures with PhenoAge acceleration in the same main model: per s.d. (area exposures per national s.d.) or yes versus no. Filled, 95% CI excludes 0. **d**, Associations of the seven area exposures with PhenoAge, KDM (main model) and ProtAge (state-level factors only, because Olink was measured in one central laboratory). Tiles show estimates (s.d. per national s.d.) on a scale that ends at ±0.3 s.d., the range of the personal exposures in **c**. Dots, 95% CI excludes 0. In **c** and **d**, intervals use the larger of the cell- and state-clustered standard errors. n = 165,480 (**a**); 165,240 (PhenoAge, **b**–**d**), 147,710 (KDM) and 7,400 (ProtAge); personal exposures as in **Table 3**. Estimates in **Table 2**, **Supplementary Tables 2, 3 and 8**. KDM, Klemera–Doubal method; PM, fine particulate matter; ProtAge, proteomic age; s.d., standard deviation.

**Table 2.** Area exposures and biological age in the nationwide main model.

| **Exposure** | **Main model, PhenoAge (95% CI)** | **P** | **Main model, KDM (95% CI)** | **ProtAge, state factors (95% CI)** | **Effective states, main / state FE** |
|---|---|---|---|---|---|
| PM | 0.033 (0.004–0.063) | 0.098 | −0.002 (−0.028 to 0.024) | 0.014 (−0.018 to 0.046) | 15.1 / 4.5 |
| Heat days | −0.029 (−0.058 to 0.001) | 0.050 | −0.011 (−0.042 to 0.020) | −0.031 (−0.077 to 0.015) | 16.6 / 7.2 |
| Wildfire-smoke days | 0.004 (−0.028 to 0.037) | 0.88 | −0.009 (−0.026 to 0.008) | 0.026 (0.003–0.049) | 10.7 / 2.0 |
| Social vulnerability | 0.027 (−0.003 to 0.055) | 0.057 | 0.016 (−0.013 to 0.045) | 0.043 (0.003–0.082) | 4.0 / 3.6 |
| Urban built environment | −0.002 (−0.030 to 0.025) | 0.88 | −0.011 (−0.031 to 0.010) | −0.023 (−0.051 to 0.006) | 3.3 / 2.9 |
| Environmental-burden rank | 0.023 (−0.010 to 0.055) | 0.26 | −0.001 (−0.027 to 0.026) | −0.033 (−0.079 to 0.013) | 15.2 / 7.4 |
| Climate rank | −0.004 (−0.028 to 0.021) | 0.74 | 0.001 (−0.019 to 0.020) | 0.012 (−0.020 to 0.044) | 11.0 / 6.8 |
| Hurricane frequency (storm exposure) | 0.006 (−0.018 to 0.030) | 0.53 | 0.012 (−0.010 to 0.033) | −0.055 (−0.095 to −0.016) | – |

CI, confidence interval; FE, fixed effects; KDM, Klemera–Doubal method; PM, fine particulate matter; ProtAge, proteomic age; s.d., standard deviation. Data are rank-normal clock acceleration, s.d. per national s.d. of the exposure. Main model: base covariates, nine state-level factors and fixed effects for the health-care organization (n = 165,240 for PhenoAge and 147,710 for KDM). ProtAge: base covariates and state-level factors only, because Olink was measured in one central laboratory (n = 7,400). P: wild-cluster restricted bootstrap by state (1,999 replicates), main model, PhenoAge. Effective states: inverse Herfindahl index of the squared residual exposure, main model / state fixed effects. Estimates without geographic adjustment are in Extended Data Fig. 1 and Supplementary Table 3, with their interpretation under the pre-specified rules. Storm exposures were pre-specified as negative-control exposures and serve as a check for regional bias.

**Table 3.** Personal exposures and PhenoAge acceleration in the clock cohort.

| **Exposure** | **n** | **Main model, β (95% CI)** | **Within states, β (95% CI)** | **Replicated / held-out** | **No major chronic disease** | **Mutually adjusted within states (95% CI)** | **Robust** |
|---|---|---|---|---|---|---|---|
| Food insecurity | 80,850 | 0.290 (0.257–0.322) | 0.308 (0.279–0.338) | yes / yes | 0.265 | 0.149 (0.111–0.187) | yes |
| Current smoking | 159,560 | 0.199 (0.105–0.293) | 0.225 (0.172–0.279) | yes / yes | 0.234 | 0.136 (0.085–0.188) | yes |
| Housing instability | 163,240 | 0.175 (0.125–0.225) | 0.199 (0.173–0.225) | yes / yes | 0.181 | −0.024 (−0.071 to 0.024) | no |
| Income (per s.d.) | 135,470 | −0.169 (−0.185 to −0.153) | −0.183 (−0.197 to −0.169) | yes / yes | −0.142 | −0.085 (−0.098 to −0.071) | yes |
| Education (per s.d.) | 162,780 | −0.131 (−0.153 to −0.108) | −0.143 (−0.158 to −0.129) | yes / yes | −0.114 | −0.052 (−0.067 to −0.038) | yes |
| Depressive symptoms (PHQ-9) | 36,130 | 0.102 (0.087–0.117) | 0.106 (0.093–0.120) | yes / yes | 0.097 | 0.086 (0.068–0.104) | yes |
| Perceived stress (PSS-4) | 76,110 | 0.081 (0.070–0.092) | 0.087 (0.078–0.096) | yes / yes | 0.080 | 0.020 (0.001–0.038) | yes |
| Uninsured | 162,470 | 0.089 (0.007–0.171) | 0.070 (0.006–0.134) | yes / no | 0.065 | −0.022 | no |
| Loneliness | 78,440 | 0.066 (0.056–0.075) | 0.068 (0.059–0.076) | yes / yes | 0.061 | 0.004 (−0.010 to 0.017) | yes |
| Neighborhood social disorder | 78,260 | 0.051 (0.041–0.060) | 0.057 (0.048–0.067) | yes / yes | 0.047 | 0.002 | yes |
| Anxiety symptoms (GAD-7) | 36,770 | 0.055 (0.042–0.068) | 0.057 (0.046–0.067) | yes / yes | 0.056 | −0.061 | no |
| Adverse childhood experiences | 36,850 | 0.054 (0.043–0.066) | 0.056 (0.048–0.065) | yes / yes | 0.054 | 0.006 | yes |
| Social support | 78,400 | −0.054 (−0.061 to −0.046) | −0.055 (−0.062 to −0.048) | yes / yes | −0.047 | 0.013 | no |
| Delayed care (count) | 99,230 | 0.052 (0.042–0.062) | 0.054 (0.047–0.062) | yes / yes | 0.050 | 0.013 (0.000–0.027) | yes |
| Discrimination | 78,230 | 0.046 (0.036–0.056) | 0.048 (0.038–0.058) | yes / yes | 0.054 | 0.000 | yes |
| Neighborhood physical disorder | 78,060 | 0.037 (0.028–0.047) | 0.043 (0.033–0.053) | yes / yes | 0.034 | −0.001 | no |
| Former smoking | 159,560 | 0.023 (0.013–0.032) | 0.019 (0.009–0.028) | no |  |  |  |
| AUDIT-C | 60,520 | 0.005 (−0.009 to 0.020) | 0.003 (−0.011 to 0.018) | no |  |  |  |

AUDIT-C, Alcohol Use Disorders Identification Test–Consumption; CI, confidence interval; CRP, C-reactive protein; GAD-7, Generalized Anxiety Disorder 7-item scale; PHQ-9, Patient Health Questionnaire 9-item depression scale; PSS-4, 4-item Perceived Stress Scale; s.d., standard deviation.
Data are PhenoAge acceleration (CRP term fixed) on the rank-normal scale, per s.d. of continuous exposures or 1 vs 0 for binary exposures, all participants. Main model: base covariates, nine state-level factors and fixed effects for the health-care organization. Within states: base model with state fixed effects, same sample. Replicated: discovery q < 0.05 and replication P < 0.05 with the same sign; held-out: P < 0.05 with the same sign in the West region. Robust: replicated, held-out confirmed, CI excluding zero without major chronic disease, and the same sign when all replicated exposures are fitted together (within states). Counts rounded to 10.

### Area environment and biological age

We first tested whether the environment of the home area was associated with biological age once these regional differences were accounted for. In the main model, the seven area exposures were not associated with PhenoAge acceleration. Estimates ranged from −0.03 to 0.03 s.d. per national s.d., and every 95% CI lay between −0.06 and 0.07 (**Fig. 2c** and **Table 2**). Only PM had an interval that excluded zero (0.033, 0.004–0.063). This met our pre-specified criteria for a small exploratory association, but the bootstrap by state did not confirm it, and same-day serum chloride, a negative-control outcome, was also associated with PM.

Results were similar for the other clocks (**Fig. 2d** and **Supplementary Table 3**). For KDM, all seven intervals included zero. ProtAge was measured in one central laboratory and could therefore be adjusted for the state-level factors only. Its small associations with wildfire smoke and social vulnerability were confirmed neither by the bootstrap by state nor by calibrated intervals. We calibrated these intervals against simulated exposures, random maps with the geographic structure of the real exposure but no effect (Methods). In the same model, hurricane frequency had an association with ProtAge of similar size (**Table 2**).

Comparisons within states, our secondary analysis, gave similar estimates with wider intervals, because they rested on fewer effective states (**Extended Data Fig. 1b**). Within states, 19 of 20 area composites were statistically equivalent to no association (**Extended Data Figs. 2–4** and **Supplementary Table 4**). This excludes effects larger than about half a year of PhenoAge per within-state interquartile range. Hurricane frequency, however, was associated with older PhenoAge within states (0.90 years per interquartile range, 95% CI 0.43–1.36; **Supplementary Table 5**), and this association was no longer present after adjustment for the laboratory (**Supplementary Table 6**).

### Personal circumstances and biological age

We then examined 18 personal exposures from the All of Us surveys, covering lifestyle, socioeconomic position, psychosocial stress, childhood adversity, perceived neighborhood disorder, delayed care and mental health. To guard against chance findings, we tested each in a discovery half and a replication half drawn from three Census regions, and then in the West, a region held out from discovery. We call an exposure replicated when it was associated with the outcome in the discovery half (Benjamini–Hochberg q < 0.05) and again in the replication half (P < 0.05, same direction).

Unlike the area exposures, personal circumstances were consistently associated with biological age. Of the 18 exposures, 16 replicated for PhenoAge, and 15 were also associated in the held-out region (**Fig. 3a,b**, **Table 3**, **Extended Data Fig. 5** and **Supplementary Table 7**). The largest associations in the main model were for food insecurity (0.29 s.d., 95% CI 0.26–0.32), current smoking (0.20 s.d.), housing instability (0.18 s.d.) and income (−0.17 per s.d.; **Supplementary Table 8**). These were five to nine times larger than the largest area association, and this also held for income, which was measured per s.d. like the area exposures (**Fig. 2c**). Exposures associated with older PhenoAge were also associated with worse sustained attention, measured with the gradual-onset continuous performance task (GradCPT). All 18 replicated for GradCPT sensitivity, whereas none replicated for inhibitory control, measured with the Flanker test (**Fig. 3b,c**).

**Fig. 3.**
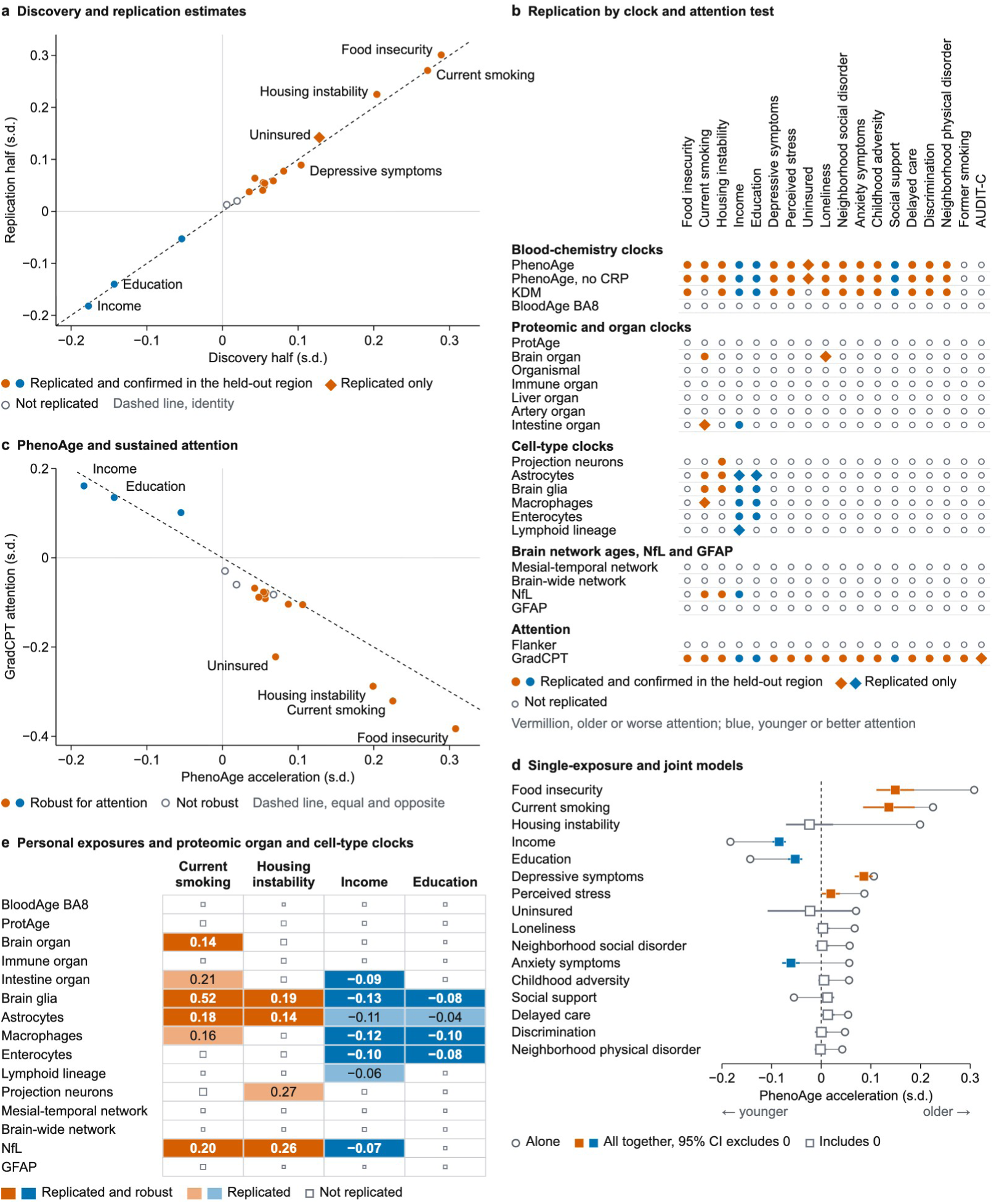
Replication of personal exposures across regions, clocks and attention. **a**, Associations of the 18 personal exposures with PhenoAge acceleration in the discovery half against the replication half (rank-normal s.d. per s.d., or 1 vs 0 for binary exposures). Halves were drawn within states from three Census regions. Filled circles, replicated and confirmed in the held-out West region; diamond, replicated only; open circles, not replicated; dashed line, identity. **b**, Replication status of each exposure for every clock and attention test in the base model, with the symbols of **a**. Vermillion, older or worse attention; blue, younger or better attention. **c**, The same exposures for PhenoAge (x) and GradCPT sensitivity (y; higher = better attention). Filled, meets the robustness rule for GradCPT; dashed line, y = −x. **d**, Each replicated exposure alone (open circle) and when all replicated exposures are fitted together (square; filled when the 95% CI excludes 0). **e**, Proteomic organ and cell-type clocks for the four exposures with robust associations. Dark tiles, replicated and robust; light tiles, replicated but not robust; numbers are β for replicated cells (base model). Open squares, not replicated, sized by |β|. n per exposure: PhenoAge in **Table 3**; GradCPT and Olink in **Supplementary Table 7** (Olink about 7,000–8,000). Replicated: discovery q < 0.05 and replication P < 0.05 with the same sign. Robust: held-out confirmation, a CI excluding 0 without major chronic disease and the same sign in the joint model (**Extended Data** Fig. 6c). GradCPT, gradual-onset continuous performance task (sustained attention).

Many of these exposures overlap, so we fitted them together. Five remained independently associated with PhenoAge in the main model: food insecurity, current smoking, low income, low education and depressive symptoms. The associations of perceived stress, loneliness, discrimination, childhood adversity and neighborhood disorder fell to near zero when fitted together, which is consistent with one shared adversity factor rather than several independent ones (**Fig. 3d** and **Supplementary Table 8**). The associations were similar in people without major chronic disease (**Extended Data Fig. 6** and **Supplementary Table 9**). Markers of acute illness explained only part of them: with albumin, white-cell count and lymphocyte percentage held at their medians, the estimates were 12–30% smaller and all intervals still excluded zero (**Supplementary Table 10**). Adult height, which these exposures cannot change in adulthood, was associated with 15 of the 18 personal exposures, and serum chloride with 5 (**Supplementary Table 8**). This pattern suggests confounding by early-life and socioeconomic background. In the Olink proteomics subset, 15 associations of smoking, housing instability, income or education with cell-type ages, organ ages and neurofilament light were robust (**Fig. 3e** and **Extended Data Fig. 7**).

### Psychosocial adversity, dementia and stroke

Because the psychosocial exposures shared one common factor, we combined loneliness, perceived stress, discrimination, adverse childhood experiences, food insecurity and low social support into a psychosocial adversity index. Each s.d. of the index was associated with 0.103 s.d. older PhenoAge (95% CI 0.091–0.114), and with 0.062 s.d. after adjustment for socioeconomic position (**Fig. 4a**). It was also associated with older KDM and worse GradCPT performance. Two of three negative-control outcomes were not null: greater adversity was associated with slightly lower adult height and slightly higher serum chloride, whereas sodium was unrelated (**Extended Data Fig. 8a** and **Supplementary Table 8**).

**Fig. 4.**
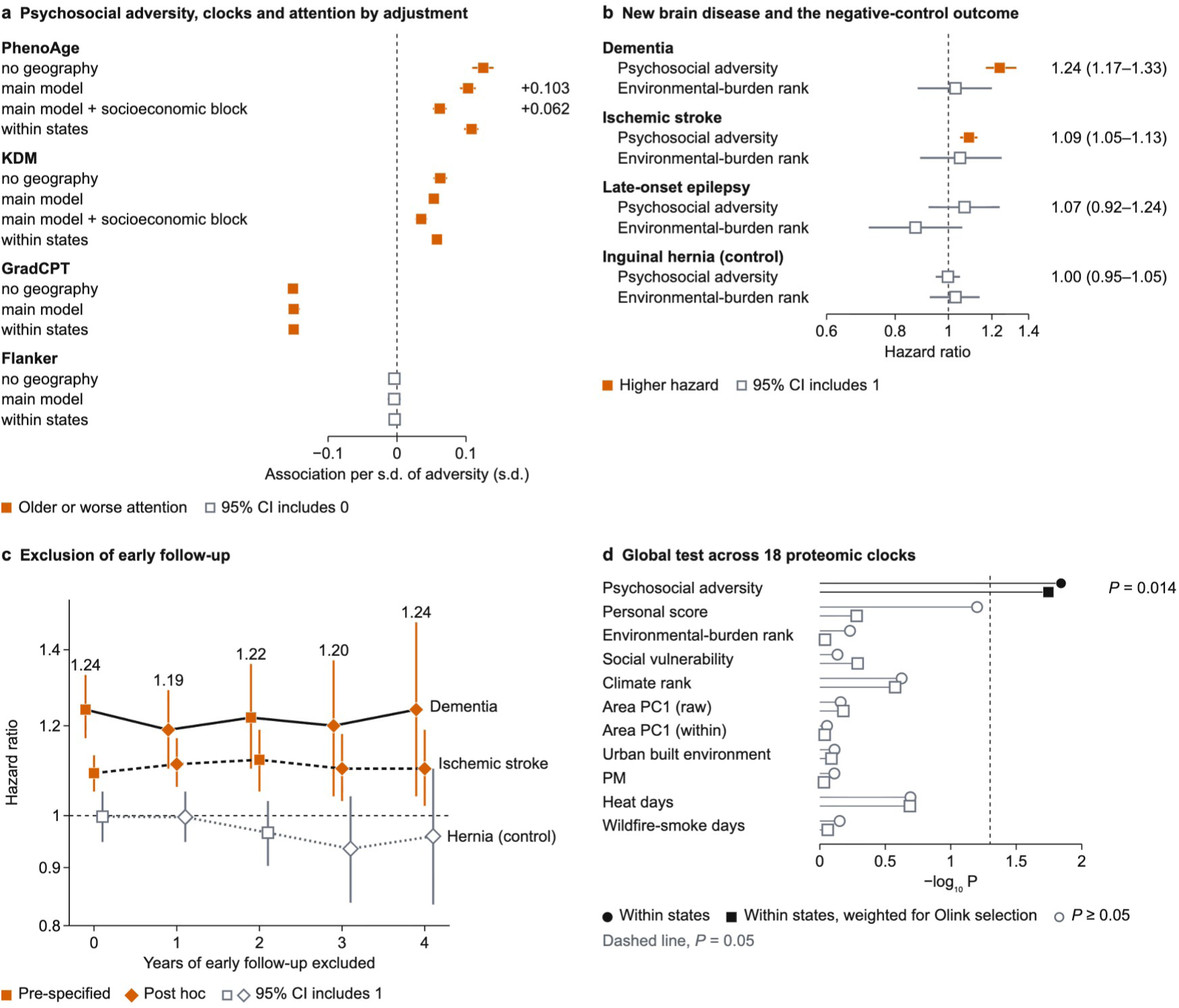
Psychosocial adversity, biological age and brain disease. **a**, Psychosocial adversity index (per s.d.) and PhenoAge, KDM, GradCPT and Flanker: without geography, in the main model with and without the socioeconomic block (state-level factors and health-care-organization fixed effects, or state-level factors only for the remotely tested attention tasks) and within states. Filled, 95% CI excludes 0; printed values, main model for PhenoAge. **b**, Hazard ratios per s.d. of psychosocial adversity and of the environmental-burden rank for new dementia, ischemic stroke, late-onset epilepsy and inguinal hernia (negative-control outcome), in the main model with entry at enrollment and no lag. Filled, 95% CI excludes 1; printed values, adversity. **c**, Hazard ratios per s.d. of adversity for dementia, ischemic stroke and hernia with the first 0–4 years of follow-up excluded. Lags of 0 and 2 years were pre-specified (squares); lags of 1, 3 and 4 years are post hoc (diamonds). Open markers, 95% CI includes 1; printed values, dementia. **d**, Simes global test across the 18 Olink clocks for each composite, within states (circles) and with selection weights for the Olink subset (squares). Filled, P < 0.05; dashed line, P = 0.05. In **b** and **c**, Cox models on the age scale, with baseline hazards stratified by health-care organization, adjustment for the state-level factors and standard errors clustered by state. Bars are 95% CIs. n = 79,170 (PhenoAge), 59,960 (GradCPT) and 1,860 (ProtAge); main-model estimates in **Supplementary Tables 8 and 11**, lags in **Supplementary Table 12**; Cox sample sizes and events in **Supplementary Table 14**. GradCPT, gradual-onset continuous performance task; KDM, Klemera–Doubal method; ProtAge, proteomic age.

If adversity marks processes that lead to disease, it should also be associated with later brain disease. Each s.d. of the index was associated with a higher risk of new dementia (hazard ratio 1.24, 95% CI 1.17–1.33) and ischemic stroke (1.09, 1.05–1.13; **Fig. 4b** and **Supplementary Table 11**). Inguinal hernia, whose diagnosis depends on contact with health care but which adversity is not expected to cause, was unrelated (1.00). Early symptoms of dementia could raise adversity scores before diagnosis, so we excluded the first years of follow-up. The dementia association remained after excluding two years (1.22, 1.10–1.36) and, in a post hoc check, three or four years (1.20 and 1.24; **Fig. 4c** and **Supplementary Table 12**). Most participants completed the survey after enrollment, so we also started follow-up at the survey date. This gave similar results (dementia 1.23, 1.12–1.34; **Supplementary Fig. 1a** and **Supplementary Table 13**), which did not weaken when the first one or two years after the survey were excluded (1.25 and 1.34). Longer lags could not be examined, because follow-up after the survey rarely exceeded three years.

Area exposures, by contrast, were not convincingly associated with these diseases. The environmental-burden rank was not associated with any of the four outcomes (**Fig. 4b**). Heat, wildfire smoke and the climate rank were associated with dementia or stroke, but to a similar degree with inguinal hernia, which suggests regional differences in diagnosis rather than in disease. Social vulnerability was associated with a lower risk of dementia. Of the 21 area–disease pairs, only one passed the pre-specified comparison with hernia. A more urban environment was associated with a lower risk of late-onset epilepsy, without correction for multiple testing (**Extended Data Fig. 8b**–e, **Supplementary Tables 14 and 15**).

The association of adversity with PhenoAge was stronger in women (**Extended Data Fig. 9**). Across the 18 Olink clocks, only the psychosocial index passed the pre-specified global test (**Fig. 4d**).

### Contributions of area and personal exposures to biological age

Finally, we compared area and person directly by asking how much of the variation in biological age each explained. In held-out data, 34 area indicators increased the explained variance (R²) of PhenoAge acceleration by 0.07 percentage points (0.0007), whereas personal socioeconomic position added 2.4 percentage points (**Fig. 5a** and **Supplementary Table 16**). Prediction scores built from area indicators had no predictive value within states. Scores built from personal exposures did not outperform a simple benchmark of education, income and insurance (**Extended Data Fig. 10** and **Supplementary Table 17**).

**Fig. 5.**
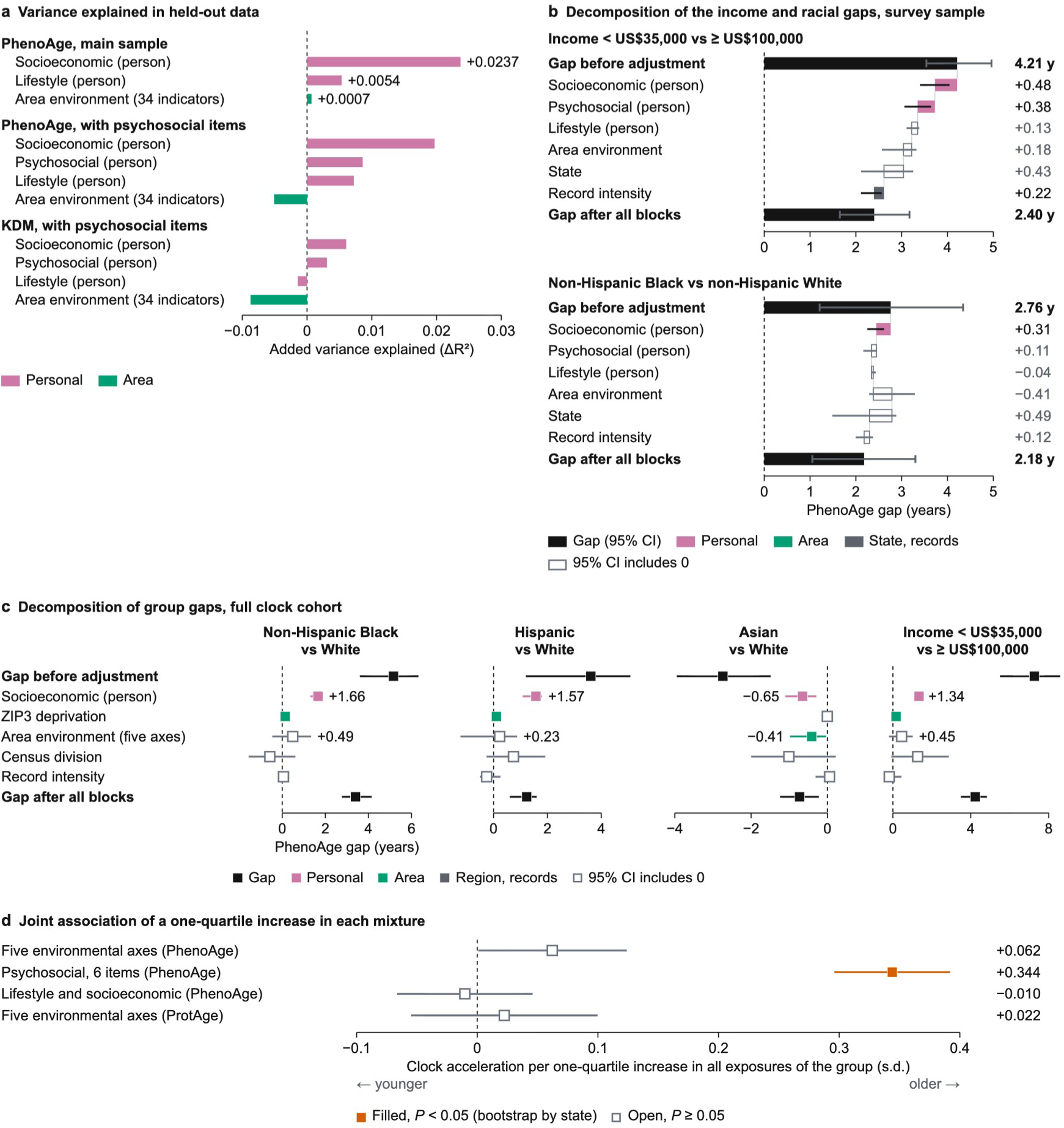
Contributions of area and personal exposures to biological age. **a**, Increase in held-out R² of PhenoAge (or KDM) acceleration over the base model when personal (pink) or area (green) blocks are added. Base model: age, sex, race and ethnicity, year, urbanicity, record intensity and state; random 50/50 split. **b**, Gelbach decomposition of the income and Black–White gaps in PhenoAge acceleration in the survey sample. Each block’s share is subtracted in turn from the gap before adjustment, and its interval is drawn at its own step. Filled, state-bootstrap 95% CI excludes 0. **c**, The same decomposition in the full clock cohort for the Black–White, Hispanic–White, Asian–White and income gaps, with individual socioeconomic position, ZIP3 deprivation, regional environment (the five axes and log cell population), Census division and record intensity. Filled, state-bootstrap 95% CI excludes 0. **d**, Quantile g-computation: joint effect ψ of a one-quartile increase in all components of a mixture, with 95% CI (standard errors clustered by cell). Filled, P < 0.05 by the bootstrap by state. In the lifestyle and socioeconomic mixture, components with negative and positive associations cancel, so its ψ is uninformative rather than null. n = 23,150 (main sample) and 8,940 (survey subsample) in **a**; group sizes in **Supplementary Tables 18 and 19**. KDM, Klemera–Doubal method.

The same held for differences between groups. People with household incomes below US$35,000 had PhenoAge acceleration 4.21 years higher than those with incomes of US$100,000 or more. Personal socioeconomic position accounted for 0.48 years of this gap and psychosocial exposures for 0.38, whereas the area environment accounted for 0.18 years, with a confidence interval including zero (**Fig. 5b** and **Supplementary Table 18**). In the full clock cohort, area environment accounted for at most 0.5 years of any racial, ethnic or income gap, and personal socioeconomic position for 1.3–1.7 years (**Fig. 5c**). When all components of a mixture rose by one quartile, the five environmental axes were associated with 0.062 s.d. older PhenoAge (P = 0.10) and the psychosocial exposures with 0.344 s.d. (P < 0.001), most of it from food insecurity (**Fig. 5d** and **Supplementary Table 19**).

## Discussion

Here we found that, across the United States, biological age was far more closely associated with the circumstances of the person than with the environment of the area. Once differences between states and laboratories were accounted for, seven area exposures had associations close to zero with blood-chemistry and proteomic clocks. Food insecurity, low income and education, smoking and depressive symptoms, in contrast, were associated with older biological age in both halves of the cohort and in a held-out region. Psychosocial adversity was also associated with later dementia and stroke. Apparent regional differences in PhenoAge largely reflected the laboratory that processed the blood rather than the area.

Earlier reports of area effects came mostly from designs with limited control for region. These include studies in a single health system^11^, models without assessment-center or regional terms^12^ and tract-level models without regional adjustment^13^. An earlier All of Us analysis linked PM2.5 in three-digit ZIP code areas to stroke without regional terms^27^. Analyses across countries have linked structural inequality, air quality and social and political conditions to older brain age and faster aging^28–30^, and inequality between countries and US states to lower brain volume^31^. Such designs assign one exposure value to everyone in a country or state, so the number of independent comparisons is the number of units, not of participants. Regional control can even reverse an association. In UK Biobank, the hazard ratio of death per 10 µg/m³ of PM2.5 was 1.25 with control for recruitment center and 0.82 without^32^. We saw the same problem in our unadjusted comparisons, in which greater environmental burden was associated with younger biological age. This association was no longer present after adjustment for the laboratory and for state-level factors, most of them socioeconomic. This suggests confounding by the laboratory or by socioeconomic status.

We found the same pattern as studies that guarded against regional confounding. In UK Biobank, 25 mainly personal and household exposures, together with small-area deprivation, explained 17 percentage points of additional variation in mortality, against less than 2 for polygenic scores^20^. In the Health and Retirement Study, long-term PM2.5 was not clearly associated with epigenetic age acceleration, whereas short-term heat was^33^. In the same cohort, the association of census-tract socioeconomic status with PhenoAge was no longer present after adjustment for smoking^34^. In All of Us, a participant-level measure of social and material vulnerability was more strongly associated with new depression than recent heat or wildfire smoke^35^.

We also compared participants within states, the usual remedy for regional confounding. Such comparisons use only a narrow range of exposure, and in our data they still showed an association with hurricane frequency. The nationwide model, adjusted for state-level factors and the laboratory, rested on more states and gave intervals about half as wide, and both analyses supported the same conclusion. Adjustment for state-level factors could, however, remove part of a real area effect. Several of these factors, such as state poverty, uninsurance and education, measure constructs similar to social vulnerability. For social vulnerability and urban form, the main model rested on only 4.0 and 3.3 effective states, so these two estimates are weakly informed.

We studied exposure at the level of large areas, not the exposure of individuals. Each cell averages about 12,400 km², so the linkage compares regions rather than neighborhoods or streets, and it cannot exclude effects of pollution, heat or deprivation that vary within a cell. In public census-tract data, the cell value captured 72% of a resident’s tract PM2.5 but only 8–12% of tract poverty, insurance and education (**Supplementary Fig. 2** and **Supplementary Table 20**). Finer measures of deprivation have been associated with aging in UK Biobank and Whitehall II^15,16,20^. Studies of people who moved have found that place of residence is associated with mortality in older Americans, in part through health care^36^. County-level disadvantage in adolescence has been associated with faster epigenetic aging^37^. Even at this scale, we cannot exclude small effects. For PM, the main model excluded associations larger than 0.063 s.d. per national s.d., so an effect of the size reported in UK Biobank, about 0.04 years per interquartile range^38^, cannot be ruled out.

The person-level results agree with recent work on biological aging clocks. In Whitehall II, low education and neighborhood deprivation were associated with older immune, kidney and lung proteomic ages^15^. Cell-type clocks were older across many cell types in people who smoked and were obese^8^. Lower income, less education and smoking were associated with older epigenetic age in US young adults^39^, and in the Health and Retirement Study so was food insecurity^40^, the strongest independent personal exposure in our data. We add replication in a held-out region, independence from the laboratory and follow-up from the date of the survey.

An alternative interpretation of the different associations of area-level exposures and personal adversity concerns the temporal dynamics of stress and recovery. Environmental challenges need not have uniformly harmful biological effects. Natural disasters, for example, can elicit severity-dependent reproductive responses, with increased fertility after less severe storm advisories and decreased fertility after more severe events^41^. Biological age can also increase rapidly in response to acute physiological stress and decrease upon recovery^9^. These observations raise the possibility that biological aging reflects not simply cumulative exposure to adversity but the balance between stress-induced damage and endogenous adaptive and restorative responses. Persistent material and psychosocial adversity may compromise these responses by limiting opportunities for recovery. Our data cannot distinguish transient from sustained effects, nor can they demonstrate biological rejuvenation^42^. Longitudinal studies should examine whether the duration, intensity and recoverability of adversity, rather than its environmental or personal origin, determine its consequences for biological aging.

These results have practical consequences. Food insecurity, financial strain, smoking, depressive symptoms and psychosocial adversity can be asked about in a clinic and acted on. Recent work has called for composite, multilevel measures of social determinants^43^. We found, however, that neither area nor personal composite scores predicted biological age better than education, income and insurance alone. Studies that link biobanks to area exposures need to account for regional differences and laboratories. A null result of this kind does not show that pollution or heat is harmless, only that this linkage could not detect harm.

This study has limitations. First, the clocks were measured once, and PhenoAge came from routine clinical blood draws with a wide distribution (s.d. of acceleration 12.3 years). Second, area exposures were assigned from a single, static address to large areas (about 12,400 km² on average). Residence duration was not available, because 99% of participants had a single address record, and people who had moved were assigned the exposure of their latest address. Such misclassification and the coarse grid reduce the power of the linkage to detect smaller area effects. Third, personal exposures were self-reported, and their associations may partly reflect reverse causation, because illness can lead to financial strain, food insecurity and depression. The association with dementia may also include early symptoms that preceded diagnosis. It remained similar when we excluded the first one or two years after the survey, or the first three or four years after enrollment. Follow-up after the survey, however, was too short to exclude three years. Fourth, adult height and serum chloride were associated with many personal exposures, so early-life and socioeconomic background probably contribute to the person-level associations. Fifth, survey exposures were available only for a subset, and participants who complete the surveys differ from other All of Us participants^44^. Olink clocks were available for 7,400 participants. Finally, storm frequency served as a check for regional bias, but storms may have real effects on health, so a storm association does not by itself prove bias.

At the regional scale of this linkage, area environmental and social indices showed no robust association with biological aging once differences between states and laboratories were accounted for, whereas personal adversity did. Efforts to slow biological aging in disadvantaged people may be more effective if they address material and psychosocial circumstances than if they are based on area rankings.

## Methods

### Data source and ethics

All of Us is a US cohort that enrolls adults through participating health-care organizations and directly, with an emphasis on groups underrepresented in biomedical research^26^. Participants consent to share electronic health records (EHR), complete surveys and may donate biospecimens. We used the Controlled Tier curated data repository version 9 (CDR C2025Q4R6) within the Researcher Workbench. All analyses ran inside the enclave, and only aggregate results that met the All of Us dissemination policy were exported. The All of Us Institutional Review Board oversees the program. Analyses of the curated data under the Data Use and Registration Agreement do not require separate review. The study follows the STROBE guidelines.

### Area environment: the CHEL linkage

The CLAD Hexagonal Environmental Linkage (CHEL) is an off-cycle All of Us dataset (C_v9_R2_clad_chel_hex_offcycle; documentation at https://support.researchallofus.org/hc/en-us/articles/55367915564180-Introduction-to-the-CLAD-Hexagonal-Environmental-Linkage-CHEL). Participant addresses from the program’s address history were geocoded with DeGAUSS and PostGIS and assigned to H3 resolution-3 hexagons (https://h3geo.org). These cells average about 12,400 km², and unlike counties or ZIP codes their size does not depend on population density. More than 30 indicators are aggregated to each cell by area or population weighting and percentile normalization. They come from the American Community Survey, the Environmental Protection Agency, the PLACES project of the Centers for Disease Control and Prevention (CDC), TomTom and climate data sets. Intersections of cells with three-digit ZIP code areas (ZIP3) that have fewer than 20,000 residents are reassigned or censored, and American Indian and Alaska Native participants are generalized to a non-informative code. Two releases exist (2022 and 2024), and the 2024 release omits PM and ozone. We used one release per variable, fixed before analysis. In practice, 99% of participants had a single address record, dated to the year the address was captured. Exposure was therefore assigned from the latest address on file and treated as static. Residence duration and moves could not be assessed.

### Study populations

The clock cohort comprised adults aged 18–89 years with a routine complete panel. This was defined as all eight non-CRP PhenoAge analytes measured on the same date in 2016 or later, with no inpatient or emergency visit in the preceding 14 days. Time zero was the first such panel. The cognition cohorts comprised adults aged 18–89 years with at least one quality-controlled Flanker or GradCPT sitting in the Exploring the Mind battery. Time zero was the first valid sitting per task. The incident-outcome cohorts comprised adults with at least 365 days of EHR observation before enrollment, followed from enrollment, after exclusion of anyone with a qualifying code before time zero. Participants without a usable cell were excluded, and those without a recorded sex at birth were excluded from models.

### Biological-age clocks

PhenoAge was computed from albumin, creatinine, glucose, lymphocyte percentage, mean corpuscular volume, red-cell distribution width, alkaline phosphatase and white-cell count with the published coefficients^2,3^. We used the BioAge package implementation (constants 141.50225 and 0.090165)^45^. Routine C-reactive protein (CRP) was rare, so the CRP term was held at 0.2 mg/dl. PhenoAge without CRP was refitted on the Third National Health and Nutrition Examination Survey (NHANES III) with fixed public parameters. KDM used sex-specific NHANES III parameters following the BioAge implementation^4,5,45^, with systolic blood pressure, total cholesterol, glycated hemoglobin and urea added from the nearest values within 365 days. Homeostatic dysregulation was not evaluable, because only 4% of participants had all of its markers.

Acceleration for each computed clock was the residual from a natural spline of age (3 d.f.). Gaps in PhenoAge acceleration by prevalent disease and the correlations between clocks are given in **Supplementary Tables 21 and 22**.

In the Olink subset we used cached clocks as stored and never retrained them. They were proteomic age (ProtAge)^6^, six organ ages^7^, six pre-specified cell-type ages^8^ and BloodAge BA8, an eight-marker clock trained in All of Us. We added mesial-temporal and brain-wide proteomic network ages developed in our group from regional gene expression (unpublished), and age- and sex-residualized neurofilament light and glial fibrillary acidic protein.

The outcome scale was the rank-based inverse normal transformation of the age-residualized acceleration, computed on the whole frame^46,47^. We call this the rank-normal scale. Estimates in years used native units, winsorized at the 1st and 99th percentiles.

### Cognition and incident outcomes

Sustained attention was measured with the gradual-onset continuous performance task (GradCPT; sensitivity, d′)^48^ and inhibitory control with the Flanker test (interference, rate-correct score). Both were taken from sittings whose quality flags were all passed. Each was oriented so that higher values mean better performance and then z-scored.

Incident outcomes used source diagnosis codes from condition and observation records, coded in the International Classification of Diseases, Ninth and Tenth Revisions (**Supplementary Table 23**). They were dementia (aged 60 years or older), ischemic stroke (aged 40 or older), late-onset epilepsy (aged 60 or older) and inguinal hernia as the negative-control outcome (aged 40 or older). Late-onset epilepsy required a first epilepsy code confirmed by a second code within 365 days or by a new antiseizure medication within 30 days before or after it. No isolated seizure code was allowed in the preceding 730 days. Follow-up ran on the age scale to the first event, death or end of EHR observation.

### Exposures

The seven main area exposures were PM, extreme-heat days, wildfire-smoke days, the CHEL social-vulnerability rank, an urban built-environment factor, an environmental-burden rank and the CHEL climate rank. The urban factor was the first principal component of diesel PM, road and rail density, walkability and parks. The burden rank followed the method of the Environmental Justice Index. Fifteen indicators were percentile-ranked across cells, oriented so that higher means more burden, averaged within four domains (air, hazardous sites, built environment and transport, water) and then ranked across domains. In the main model each exposure was scaled per national s.d. Hurricane, tornado and strong-wind frequency (storm exposures) were pre-specified as negative-control exposures. They share the regional pattern of the exposures but were not expected to have a chronic effect on blood chemistry, attention or brain disease at this scale. Because storms could also have real effects on health, we interpreted a storm association as a warning of regional bias rather than as proof of it. Storm exposures were never used to adjust or calibrate estimates. The original plan’s five primary axes were the first five of these, and the secondary within-state analyses also used 20 composites, including principal components of 34 indicators (**Supplementary Table 24**). Health-vulnerability (PLACES) indicators were never used as exposures, because they measure area disease prevalence.

The personal exposome comprised eighteen exposures from the All of Us surveys, scored with validated ladders. Lifestyle exposures were current and former smoking and the AUDIT-C, with non-drinkers scored 0. Socioeconomic exposures were education and income rungs, being uninsured, housing instability and food insecurity (Hunger Vital Sign). Psychosocial exposures were social support (modified MOS-SS), loneliness (ULS-8), perceived stress (PSS-4) and everyday discrimination (eight items). The remaining exposures were adverse childhood experiences, perceived physical and social neighborhood disorder, the number of reasons for delayed care, and depressive (PHQ-9) and anxiety (GAD-7) symptoms. Skip answers were set to missing, reverse-keyed items were reverse-scored, and scales were prorated when a minimum number of items was answered.

The psychosocial adversity index was the mean z-score of loneliness, stress, discrimination, adverse childhood experiences, food insecurity and reversed social support, requiring at least four of the six. PHQ-9 and GAD-7 were excluded from the index, because they may also be consequences of poor health.

### Main analysis: nationwide model

The base model contained a natural spline of age (3 d.f.), sex at birth, race and ethnicity, calendar year, urbanicity (log cell population) and EHR intensity (log distinct visit dates per year of record). Race and ethnicity were grouped as Hispanic, non-Hispanic White, non-Hispanic Black, non-Hispanic Asian, and other or unknown. Cognition models added response device, touch input, test month and weekday. The main model for area exposures added nine state-level factors and fixed effects for the health-care organization. The state-level factors were computed inside the enclave from the linked cohort and standardized across participants. Five described the state’s participants: the shares who were non-Hispanic White, college-educated, uninsured or had a household income below US$35,000, and mean EHR intensity. Four were participant-weighted state means of CHEL cell values: unemployment, income below 200% of the poverty line, uninsurance and no high-school diploma. Medicaid expansion was not added, because no state policy file was brought into the enclave.

The health-care organization was the dominant source of each participant’s PhenoAge analyte records since 2016 (69 organizations). Organization labels were never exported. Participants without a recorded organization formed an extra category within their state, so that every specification used the same sample. Proteomic and organismal age were measured in one central laboratory and were fitted with the state-level factors only, as was remotely tested attention. Personal exposures were fitted with the same main model, and Cox models used the state-level factors with baseline hazards stratified by organization. Where a state lacked a factor value, it was set to the standardized mean with an indicator. Estimates with organization fixed effects alone are given in **Supplementary Table 25**. A socioeconomic block (education, household income and insurance, each with a missing category, and ZIP3 deprivation) was added in sensitivity analyses. Socioeconomic exposures were never adjusted for it.

We obtained estimates by Frisch–Waugh–Lovell partialling. Confidence intervals used the larger of two cluster-robust standard errors, clustered by cell or by state, each with the standard small-sample correction. P values came from the wild-cluster restricted bootstrap by state, with Webb weights and 1,999 replicates^49,50^, because the effective number of clusters for area exposures is the number of states. For each exposure and model we report the residual exposure s.d. relative to the national s.d. and the effective number of states (the inverse Herfindahl index of the squared residual exposure). We also simulated 400 cell-level exposures per area measure: random maps with the variance and geographic structure of the real exposure and, by construction, no effect. Analyzed like the real exposure, they gave a calibrated interval, which shows how often the regional structure alone produces an association of a given size.

A model was admissible for an exposure only if the three storm exposures were null after Holm adjustment and same-day serum sodium, chloride and adult height each had a bootstrap P ≥ 0.05^51^. We stated in advance that an area association would be reported as an exploratory association only if its interval excluded zero, the model was admissible and the calibrated interval excluded zero.

### Secondary analyses within states and regions

The secondary analysis identified area effects within states, with state fixed effects. These remove confounding by any factor that is constant within a state but use only within-state exposure variation, so estimates rest on a narrow range and become imprecise^18,52–54^. Specifications without geography and with Census-division or region fixed effects described the regional pattern, and a hybrid model split each exposure into its within-state deviation and its state mean^55^. Within-state confidence intervals used cluster-robust standard errors by cell and P values the wild-cluster restricted bootstrap by state with 9,999 replicates. Spatial+ adjustment^56^ and Moran’s I were pre-specified but not run, because neither an H3 library nor cell centroids were available in the enclave.

In this analysis, an axis was “supported within states” only if its Holm-adjusted bootstrap P across the five axes was below 0.05. In addition, no storm exposure could be significant or larger, and for clocks sodium, chloride and height each needed P ≥ 0.05. A pre-specified panel of 20 further clocks and a scan of 34 single indicators were descriptive (**Supplementary Tables 26 and 27**). An area composite was “equivalent to null” if two one-sided tests were significant against ±0.1 s.d. on the rank-normal scale and ±0.5 years, each per within-state interquartile range. Otherwise, the minimum effect detectable with 80% power was reported. Robustness analyses were the vibration of effects over all 256 combinations of eight adjustment groups^57^, quantile regression at the median and 90th percentile, and leave-one-state-out and leave-one-division-out estimation (**Supplementary Tables 28–30**).

Further checks re-expressed the within-state estimates per national s.d. and interquartile range, counted the effective states and fitted eight geographic adjustments, including parent cells that ignore state borders (**Supplementary Tables 31 and 32**). They also estimated the share of simulated exposures called significant with and without clustering, and scored an unadjusted spline model in random and state-wise hold-out samples (**Supplementary Table 33**). Cell means of personal exposures and ZIP3 deprivation served as finer area measures (**Supplementary Table 34**). Further models removed the cell-population and EHR-intensity terms (**Supplementary Table 35**).

### Personal exposures, replication and Olink

A personal exposure was “replicated” if its discovery Benjamini–Hochberg q was below 0.05 within clock and adjustment and its replication P was below 0.05 with the same sign. The discovery and replication halves were drawn within states from the three Census regions not held out, with state fixed effects. It was “held-out confirmed” if it also had P < 0.05 with the same sign in the West region, which was never used for discovery. It was “robust” if it also had an interval excluding zero in people without major chronic disease and the same sign when all replicated exposures of that clock were fitted together. Major chronic disease meant chronic kidney disease, diabetes, heart failure, chronic obstructive pulmonary disease, cancer, stroke or dementia. We also report analyses restricted to surveys completed within two years of the clock, analyses by sex and E-values^58^.

To test overlap with acute-phase markers, we recomputed PhenoAge with albumin, white-cell count and lymphocyte percentage held at the sample median. The six independent exposures were also fitted jointly with body-mass index and a count of chronic diseases. No discovery took place in the Olink subset. Pre-specified composites were tested across all cached clocks, also with inverse-probability weights for selection into the subset. A Simes global test had to reach P < 0.05 before any organ, cell or network was interpreted (**Supplementary Table 36**).

### Incident outcomes, effect modification and decomposition

We fitted Cox models on the age scale with robust standard errors clustered by state. The main model stratified baseline hazards by organization and adjusted for the state-level factors, and an alternative model stratified baseline hazards by state. Both were fitted with and without excluding the first two years. In a post hoc check, frozen before it was run, we excluded the first one to four years of follow-up from enrollment and from the survey. A lag was not estimated when fewer than 500 participants, or 20 or fewer events, remained. Because most surveys followed enrollment, a further analysis started follow-up at the later of enrollment and the first social-determinants survey and added smoking, body-mass index and seven diagnoses at entry. An association could be called “beyond regional ascertainment” only if the hernia negative control was null and, in the main model, the ratio of the disease to the hernia hazard ratio excluded 1.

Interactions with nine disease groups, female sex, age of 65 years or older, low income, low education and ethnicity were estimated in the full sample, with Benjamini–Hochberg adjustment within clock (**Supplementary Table 37**). Gaps in PhenoAge acceleration were decomposed with the Gelbach method^59^ into personal socioeconomic, lifestyle, psychosocial, place-environment, state and EHR-intensity blocks. Following the All of Us policy on stigmatizing research, gaps are described as differences in structural exposures, not as attributes of groups.

Polyexposure scores^60^ were trained by cross-fitted elastic net and counted as informative only if they outperformed a benchmark of education, income and insurance^61^ (**Supplementary Table 17**). The variance partition compared the held-out R² of the base model with and without each block of exposures. Linear quantile g-computation^62^ estimated the joint effect of a one-quartile increase in all components of a mixture (**Supplementary Table 19**).

### Resolution in public census-tract data

To assess how much exposure variation the grid captures, we used public census-tract data outside the enclave: the Environmental Justice Index 2022 (https://eji.cdc.gov) and the CDC Social Vulnerability Index 2022 (https://svi.cdc.gov). Each tract was placed in the H3 resolution-3 cell that contains its internal point in the Census Gazetteer, and the cell value was the population-weighted mean of its tracts. We split the variance of each indicator between states, between cells within states and between tracts within cells. We then planted tract-level effects of known size in a simulated outcome with the variance structure of our cohort. This descriptive analysis uses no All of Us data.

### Analysis plan

We wrote an analysis plan and froze it before any outcome was examined. Data were analyzed between 19 November and 3 December 2026. The original plan specified comparisons within states as the primary analysis. Two later extensions, each frozen before it was run, added the nationwide model with state-level factors and laboratory fixed effects, which we report as the main analysis.

Comparisons within states are reported as secondary. The plan, its extensions, deviations and pre-specified interpretations are given in **Supplementary Note 1**.

### Disclosure control

All exports passed through an export script with built-in disclosure checks. Counts of 1–20 were suppressed, including complements and nested pairs, other counts were rounded to 10, and no per-cell, per-state, per-organization or per-date output was produced. Exported files were scanned for protected values and for differences between rows. The rules of the export script and the scans are described in **Supplementary Note 2**, and the characteristics of every analytic sample, exported under the same rules, are in **Supplementary Table 38**. In tables, “SUPPRESSED” marks a value that is not applicable or withheld.

### Use of large language models

Claude (Anthropic; Claude Opus 5.5 and Claude Fable 5.2, November and December 2026) was used under the authors’ direction. It wrote and tested the analysis code on synthetic data, drafted extensions of the analysis plan, checked exported aggregates against the disclosure rules, drafted figure code, and drafted and edited the manuscript text. The authors ran every analysis in the All of Us enclave, reviewed every output, verified every reference against PubMed or Crossref and take full responsibility for the content. No participant-level data were provided to the model.

### Software

Analyses used R 4.6.1 with bigrquery, survival 3.8.6, mgcv 1.9.4, glmnet 5.0 and quantreg 6.1. Figures were drawn from the exported aggregate tables with scripted templates (HTML and JavaScript, rendered with Python 3 and Chrome), and per-panel source data accompany each figure. The map in **Fig. 1a** was drawn by code from the cartographic boundary files of the U.S. Census Bureau (states, 1:5,000,000, 2023) and the H3 grid (h3 4.5.1) on an Albers equal-area conic projection. It contains no study data. The pictograms in **Fig. 1a** were created in BioRender and placed and labeled by the authors. The code was validated before release on synthetic data with planted effects.

## Data availability

All of Us data are available to registered researchers through the Researcher Workbench (https://www.researchallofus.org). Access requires institutional registration, completion of the program’s training and signature of its Data Use and Registration Agreement; Controlled Tier access is granted to registered researchers after these steps, usually within weeks. This study used data from the All of Us Research Program’s Controlled Tier Dataset version 9 (curated data repository C2025Q4R6), available to authorized users on the Researcher Workbench, and the CHEL off-cycle dataset (C_v9_R2_clad_chel_hex_offcycle). Participant-level data cannot be shared by the authors. All aggregate results reported here are in the Supplementary Tables and the Source Data files. The public census-tract data are available from the CDC/ATSDR Environmental Justice Index (https://eji.cdc.gov; 2022 release), the CDC/ATSDR Social Vulnerability Index (https://svi.cdc.gov; 2022 release) and the US Census Bureau Gazetteer files (https://www.census.gov/geographies/reference-files/time-series/geo/gazetteer-files.html).

## Code availability

The analysis code (including the analysis of public census-tract data), the analysis plan and its extensions with their checksum records, and the synthetic-data tests are available to editors and reviewers at submission and will be deposited with a DOI on publication.

## Data Availability

This study used data from the All of Us Research Program's Controlled Tier Dataset version 9 (curated data repository C2025Q4R6) and the CHEL off-cycle dataset (C_v9_R2_clad_chel_hex_offcycle), available to authorized users on the All of Us Researcher Workbench (https://www.researchallofus.org). Access requires institutional registration, completion of the program's training and signature of its Data Use and Registration Agreement. Participant-level data cannot be shared by the authors. All aggregate results reported here are in the Supplementary Tables and the Source Data files. The public census-tract data are available from the CDC/ATSDR Environmental Justice Index (https://eji.cdc.gov; 2022 release), the CDC/ATSDR Social Vulnerability Index (https://svi.cdc.gov; 2022 release) and the US Census Bureau Gazetteer files (https://www.census.gov/geographies/reference-files/time-series/geo/gazetteer-files.html).

## Acknowledgements

We gratefully acknowledge All of Us participants for their contributions, without whom this research would not have been possible. We also thank the National Institutes of Health’s All of Us Research Program for making available the participant data examined in this study, and the Center for Linkage and Acquisition of Data (CLAD) for the CHEL linkage.

## Author contributions

K.M.S. and M.G. conceived and designed the study. K.M.S. obtained access to the data, wrote the analysis code, performed the analyses, made the figures and wrote the first draft of the manuscript. M.G. supervised the study and contributed to the analysis plan and the interpretation of the results. M.S., K.S., C.F.-A., M.P., P.W., A.S., L.D., N.F. and M.J.K. contributed to the interpretation of the results and revised the manuscript critically for important intellectual content. All authors approved the final version of the manuscript.

## Additional information

Supplementary Information is available for this paper. Correspondence and requests for materials should be addressed to Kai Michael Schubert.

## References

1. Kennedy, B. K. et al. Geroscience: linking aging to chronic disease. Cell 159, 709–713 (2014).

2. Levine, M. E. et al. An epigenetic biomarker of aging for lifespan and healthspan. Aging (Albany NY) 10, 573–591 (2018).

3. Liu, Z. et al. A new aging measure captures morbidity and mortality risk across diverse subpopulations from NHANES IV: a cohort study. PLoS Med. 15, e1002718 (2018).

4. Klemera, P. & Doubal, S. A new approach to the concept and computation of biological age. Mech. Ageing Dev. 127, 240–248 (2006).

5. Levine, M. E. Modeling the rate of senescence: can estimated biological age predict mortality more accurately than chronological age? J. Gerontol. A Biol. Sci. Med. Sci. 68, 667–674 (2013).

6. Argentieri, M. A. et al. Proteomic aging clock predicts mortality and risk of common age-related diseases in diverse populations. Nat. Med. 30, 2450–2460 (2024).

7. Oh, H. S.-H. et al. Organ aging signatures in the plasma proteome track health and disease. Nature 624, 164–172 (2023).

8. Ding, D. Y. et al. Plasma proteomic signatures of cellular aging predict human disease. Nat. Med. 32, 2060–2072 (2026).

9. Poganik, J. R. et al. Biological age is increased by stress and restored upon recovery. Cell Metab. 35, 807–820.e5 (2023).

10. Lawrence, K. G. et al. Association of neighborhood deprivation with epigenetic aging using 4 clock metrics. JAMA Netw. Open 3, e2024329 (2020).

11. Knobel, P. et al. Social vulnerability and biological aging in New York City: an electronic health records-based study. J. Urban Health 102, 240–249 (2025).

12. Pu, F. et al. Heterogeneous associations of multiplexed environmental factors and multidimensional aging metrics. Nat. Commun. 15, 4921 (2024).

13. Choi, E. Y. & Ailshire, J. A. Ambient outdoor heat and accelerated epigenetic aging among older adults in the US. Sci. Adv. 11, eadr0616 (2025).

14. Poursafa, P. & Jylhävä, J. Aging in the air we breathe: mechanisms and consequences of air pollution exposure for biological aging. Ageing Res. Rev. 122, 103297 (2026).

15. Kivimäki, M. et al. Social disadvantage accelerates aging. Nat. Med. 31, 1635–1643 (2025).

16. Oh, H. S.-H. et al. Plasma proteomics links brain and immune system aging with healthspan and longevity. Nat. Med. 31, 2703–2711 (2025).

17. Li, J. et al. Social determinants of health, accelerated biological aging, and long-term health outcomes. Nat. Commun. 17, 900 (2026).

18. Paciorek, C. J. The importance of scale for spatial-confounding bias and precision of spatial regression estimators. Stat. Sci. 25, 107–125 (2010).

19. Gilbert, B., Ogburn, E. L. & Datta, A. Consistency of common spatial estimators under spatial confounding. Biometrika 112, asae070 (2025).

20. Argentieri, M. A. et al. Integrating the environmental and genetic architectures of aging and mortality. Nat. Med. 31, 1016–1025 (2025).

21. Lakhani, C. M. et al. Repurposing large health insurance claims data to estimate genetic and environmental contributions in 560 phenotypes. Nat. Genet. 51, 327–334 (2019).

22. Ioannou, C., Nawrot, T. S. & Martens, D. S. Ambient long-term air pollution exposure and epigenetic aging clocks: a systematic review and meta-analysis. Ecotoxicol. Environ. Saf. 310, 119764 (2026).

23. Wilker, E. H., Osman, M. & Weisskopf, M. G. Ambient air pollution and clinical dementia: systematic review and meta-analysis. BMJ 381, e071620 (2023).

24. Elser, H. et al. Wildfire smoke exposure and incident dementia. JAMA Neurol. 82, 40–48 (2025).

25. Casey, J. A. & Elser, H. Notice of retraction and replacement. Elser H, et al. Wildfire smoke exposure and incident dementia. JAMA Neurol. 2025;82(1):40–48. JAMA Neurol. 82, 967–968 (2025).

26. The All of Us Research Program Investigators. The “All of Us” Research Program. N. Engl. J. Med. 381, 668–676 (2019).

27. Luo, J. et al. Contextual deprivation, race and ethnicity, and income in air pollution and cardiovascular disease. JAMA Netw. Open 7, e2429137 (2024).

28. Moguilner, S. et al. Brain clocks capture diversity and disparities in aging and dementia across geographically diverse populations. Nat. Med. 30, 3646–3657 (2024).

29. Hernandez, H. et al. The exposome of healthy and accelerated aging across 40 countries. Nat. Med. 31, 3089–3100 (2025).

30. Legaz, A. et al. The exposome of brain aging across 34 countries. Nat. Med. 32, 1838–1851 (2026).

31. Legaz, A. et al. Structural inequality linked to brain volume and network dynamics in aging and dementia across the Americas. Nat. Aging 5, 259–274 (2025).

32. Vanoli, J., Madaniyazi, L., Stafoggia, M., Ng, C. F. S. & Gasparrini, A. Confounding mechanisms and adjustment strategies in air pollution epidemiology: a case study assessment with the UK Biobank cohort. Int. J. Epidemiol. 54, dyaf163 (2025).

33. Van Dang, K., Choi, E. Y., Crimmins, E., Finch, C. & Ailshire, J. The joint effects of exposure to ambient long-term air pollution and short-term heat on epigenetic aging in the Health and Retirement Study. J. Gerontol. A Biol. Sci. Med. Sci. 80, glaf092 (2025).

34. Robinette, J. W. & Smith, J. A. Accelerated molecular aging in socioeconomically disadvantaged neighborhoods: a racial/ethnic comparison. Health Place 93, 103446 (2025).

35. Yang, S., Brown, H. E., Klimentidis, Y. C. & Sbarra, D. A. Heat anomaly, wildfire smoke, social-material vulnerability, and incident depression in a national EHR-linked cohort: a preregistered secondary analysis. J. Affect. Disord. 417, 122663 (2027).

36. Finkelstein, A., Gentzkow, M. & Williams, H. Place-based drivers of mortality: evidence from migration. Am. Econ. Rev. 111, 2697–2735 (2021).

37. Hargrove, T. W. et al. Structural disadvantage in adolescence and biological aging in early midlife. JAMA Netw. Open 9, e2611913 (2026).

38. Gao, X., Huang, N., Guo, X. & Huang, T. Role of sleep quality in the acceleration of biological aging and its potential for preventive interaction on air pollution insults: findings from the UK Biobank cohort. Aging Cell 21, e13610 (2022).

39. Harris, K. M. et al. Sociodemographic and lifestyle factors and epigenetic aging in US young adults: NIMHD Social Epigenomics Program. JAMA Netw. Open 7, e2427889 (2024).

40. Tamargo, J. A. & Cruz-Almeida, Y. Food insecurity and epigenetic aging in middle-aged and older adults. Soc. Sci. Med. 350, 116949 (2024).

41. Evans, R. W., Hu, Y. & Zhao, Z. The fertility effect of catastrophe: U.S. hurricane births. J. Popul. Econ. 23, 1–36 (2010).

42. Poganik, J. R. et al. Aging vs. biological age: conceptual considerations for age reversal claims. Cell Metab. 38, 1746–1750 (2026).

43. Migeot, J. et al. Social determinants of health and the exposome shape aging and dementia across global populations. Nat. Aging 6, 2315–2336 (2026).

44. Hysong, M. R. et al. Practical considerations for social determinant-based disease prediction in the All of Us research program. Commun. Health 1, 17 (2026).

45. Kwon, D. & Belsky, D. W. A toolkit for quantification of biological age from blood chemistry and organ function test data: BioAge. GeroScience 43, 2795–2808 (2021).

46. McCaw, Z. R., Lane, J. M., Saxena, R., Redline, S. & Lin, X. Operating characteristics of the rank-based inverse normal transformation for quantitative trait analysis in genome-wide association studies. Biometrics 76, 1262–1272 (2020).

47. Beasley, T. M., Erickson, S. & Allison, D. B. Rank-based inverse normal transformations are increasingly used, but are they merited? Behav. Genet. 39, 580–595 (2009).

48. Esterman, M., Noonan, S. K., Rosenberg, M. & DeGutis, J. In the zone or zoning out? Tracking behavioral and neural fluctuations during sustained attention. Cereb. Cortex 23, 2712–2723 (2013).

49. Cameron, A. C., Gelbach, J. B. & Miller, D. L. Bootstrap-based improvements for inference with clustered errors. Rev. Econ. Stat. 90, 414–427 (2008).

50. MacKinnon, J. G., Nielsen, M. Ø. & Webb, M. D. Cluster-robust inference: a guide to empirical practice. J. Econom. 232, 272–299 (2023).

51. Lipsitch, M., Tchetgen Tchetgen, E. & Cohen, T. Negative controls: a tool for detecting confounding and bias in observational studies. Epidemiology 21, 383–388 (2010).

52. Mummolo, J. & Peterson, E. Improving the interpretation of fixed effects regression results. Polit. Sci. Res. Methods 6, 829–835 (2018).

53. Griliches, Z. & Hausman, J. A. Errors in variables in panel data. J. Econom. 31, 93–118 (1986).

54. Frisell, T., Öberg, S., Kuja-Halkola, R. & Sjölander, A. Sibling comparison designs: bias from non-shared confounders and measurement error. Epidemiology 23, 713–720 (2012).

55. Mundlak, Y. On the pooling of time series and cross section data. Econometrica 46, 69 (1978).

56. Dupont, E., Wood, S. N. & Augustin, N. H. Spatial+: a novel approach to spatial confounding. Biometrics 78, 1279–1290 (2022).

57. Patel, C. J., Burford, B. & Ioannidis, J. P. A. Assessment of vibration of effects due to model specification can demonstrate the instability of observational associations. J. Clin. Epidemiol. 68, 1046–1058 (2015).

58. VanderWeele, T. J. & Ding, P. Sensitivity analysis in observational research: introducing the E-value. Ann. Intern. Med. 167, 268–274 (2017).

59. Gelbach, J. B. When do covariates matter? And which ones, and how much? J. Labor Econ. 34, 509–543 (2016).

60. He, Y. et al. Comparisons of polyexposure, polygenic, and clinical risk scores in risk prediction of type 2 diabetes. Diabetes Care 44, 935–943 (2021).

61. Jawadekar, N. et al. A critique and examination of the polysocial risk score approach: predicting cognition in the Health and Retirement Study. Am. J. Epidemiol. 193, 1296–1300 (2024).

62. Keil, A. P. et al. A quantile-based g-computation approach to addressing the effects of exposure mixtures. Environ. Health Perspect. 128, 47004 (2020).

