## Supplementary Information for "Personal adversity, not area environment, tracks biological aging across the United States"

**Extended Data Fig. 1 |** *Hurricanes by specification and the number of effective states.*

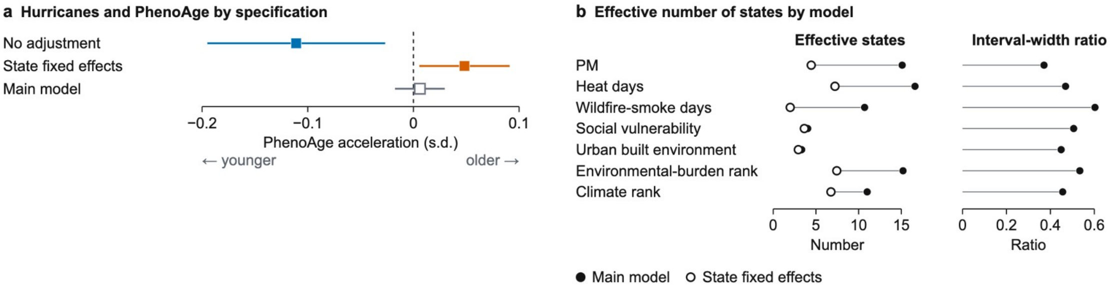


**a**, Hurricane frequency and PhenoAge acceleration (rank-normal s.d. per national s.d.) without geographic adjustment, with state fixed effects and in the main model. Filled, 95% CI excludes 0 (vermillion, older; blue, younger). **b**, Effective number of states behind each PhenoAge estimate in the main model (filled) and with state fixed effects (open), and the width of the main-model 95% CI as a multiple of the within-state width. n = 165,240. Estimates in **Table 2** and **Supplementary Table 3**.

**Extended Data Fig. 2 |** *The five environmental axes across specifications (secondary analysis).*

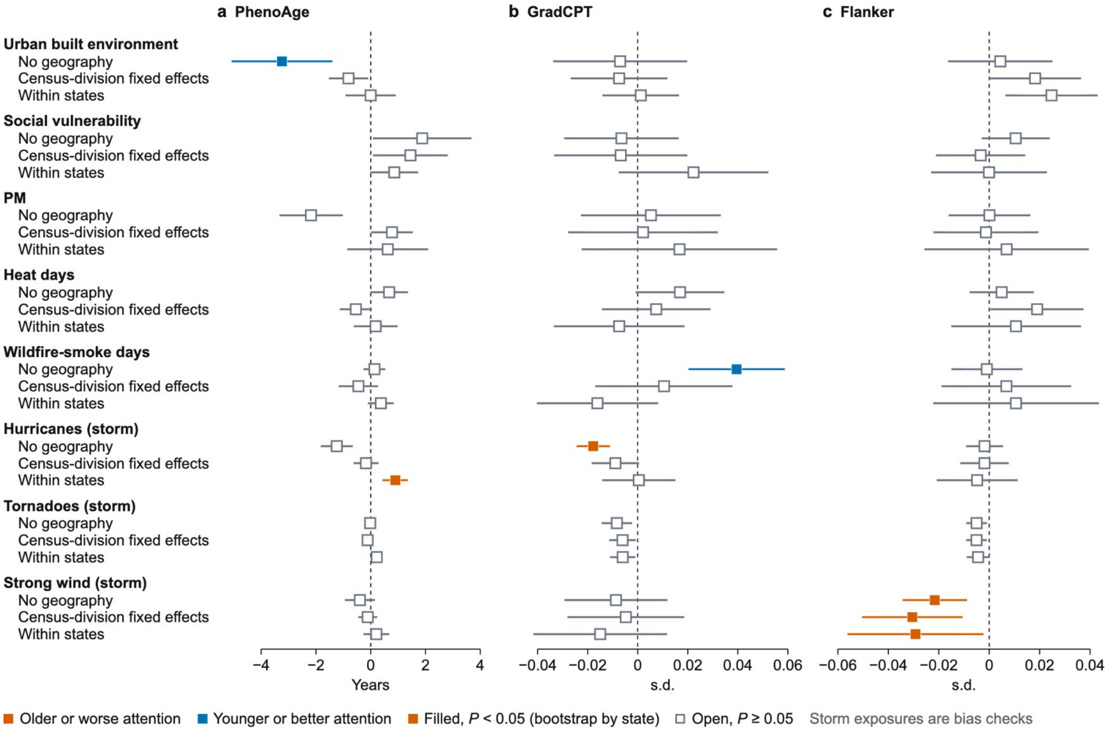


PhenoAge acceleration (years per IQR, **a**), GradCPT (**b**) and Flanker (s.d. per IQR, **c**) for the five axes and three storm exposures without geography, with Census-division fixed effects and within states. Filled, wild-cluster bootstrap $P < 0.05$ (by state); vermillion, older or worse attention; blue, younger or better attention. Storm exposures are bias checks. Bars are 95% CIs.

### **Extended Data Fig. 3 |** *Area environment and biological age within states (secondary analysis).*

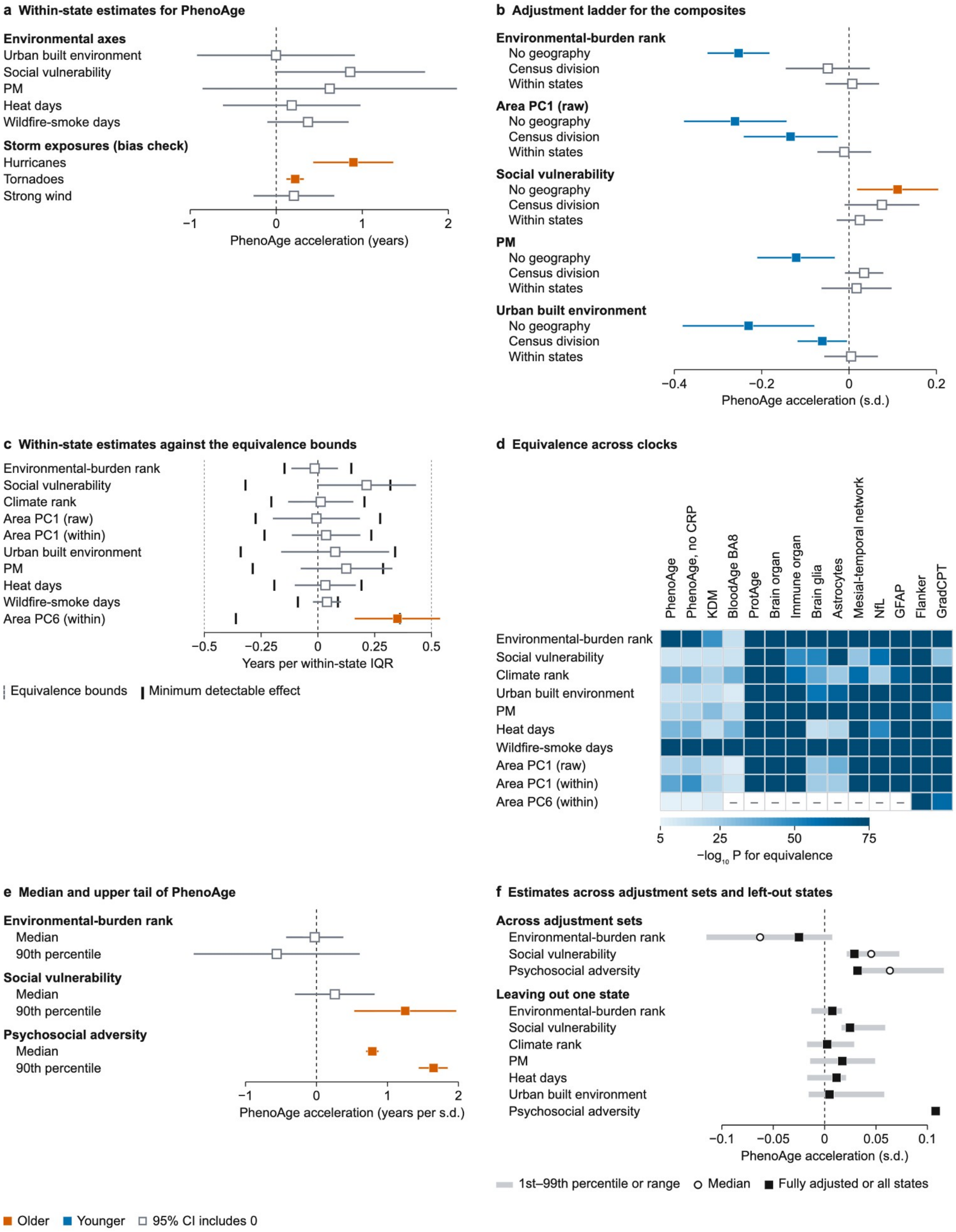


**a**, PhenoAge acceleration (years per IQR) within states (state fixed effects) for the five pre-specified environmental axes and the three storm exposures. Filled, 95% CI excludes 0. P values from the wild-cluster restricted bootstrap by state (9,999 replicates), Holm-adjusted across the five axes, are in the source data. **b**, Adjustment ladder for four area composites and the urban axis: no geography, Census-division fixed effects and state fixed effects. Outcome is rank-normalized PhenoAge acceleration. Filled, 95% CI excludes 0. **c**, Within-state estimates per within-state IQR (years) with 95% CIs (rescaled from the per-s.d. estimate by the exported IQR factor). Dotted lines, ±0.5-year equivalence bounds; black ticks, ±80%-power minimum detectable effect. Verdicts need equivalence on both the years and the rank scale (**Supplementary Table 4**). **d**, Equivalence for each composite and clock (two one-sided tests against ±0.1 s.d. of rank-normalized acceleration, within states), shaded by $-\log_{10}$ P for equivalence. Dashes, not estimated in the Olink frame. **e**, Quantile regression of raw PhenoAge (years per s.d.) at the median and the 90th percentile, with state fixed effects and standard errors clustered by state. Filled, 95% CI excludes 0. **f**, Top: 1st–99th percentile range (gray bar), median (circle) and fully adjusted estimate (square) across 256 adjustment sets. Bottom: leave-one-state-out minimum–maximum range (gray bar) and the estimate with all states (square). Bars are 95% CIs (cluster-robust by cell) unless stated otherwise. n = 165,240 for area composites in the clock cohort and 79,170 for psychosocial adversity; per-clock n in **Supplementary Table 4**.

**Extended Data Fig. 4 |** *Area composites and psychosocial adversity across all clocks.*

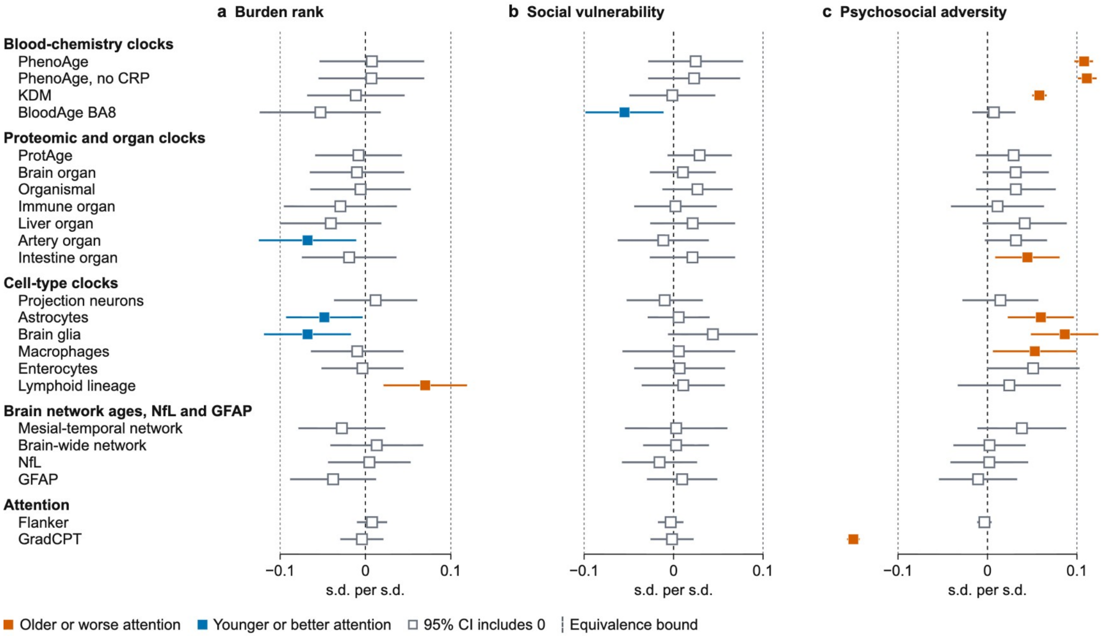


Within-state estimates (s.d. per s.d.) of the environmental-burden rank (**a**), social vulnerability (**b**) and the psychosocial adversity index (**c**) on every clock and attention test (attention oriented so that higher = better). Filled, 95% CI excludes 0 (vermillion, older or worse attention; blue, younger or better attention). Dotted lines, equivalence bounds of ±0.1 s.d.

**Extended Data Fig. 5 |** *Personal exposures across all clocks after socioeconomic adjustment.*

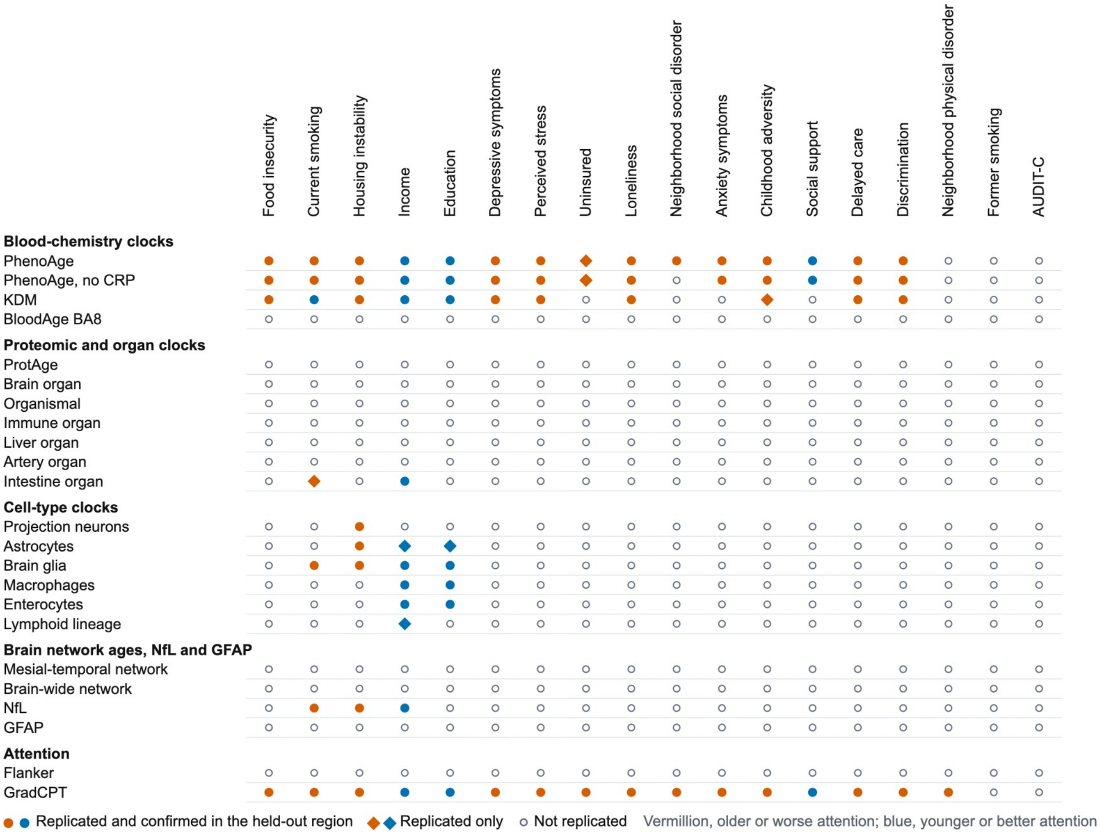



Replication status of each personal exposure for every clock and attention test with socioeconomic adjustment (base model in **Fig. 3b**). Filled circles, replicated and confirmed in the held-out region; diamonds, replicated only; open circles, not replicated. Vermillion, older or worse attention; blue, younger or better attention. Directions and estimates are in **Supplementary Table 7**.

**Extended Data Fig. 6 |** *Checks on replicated personal exposures.*

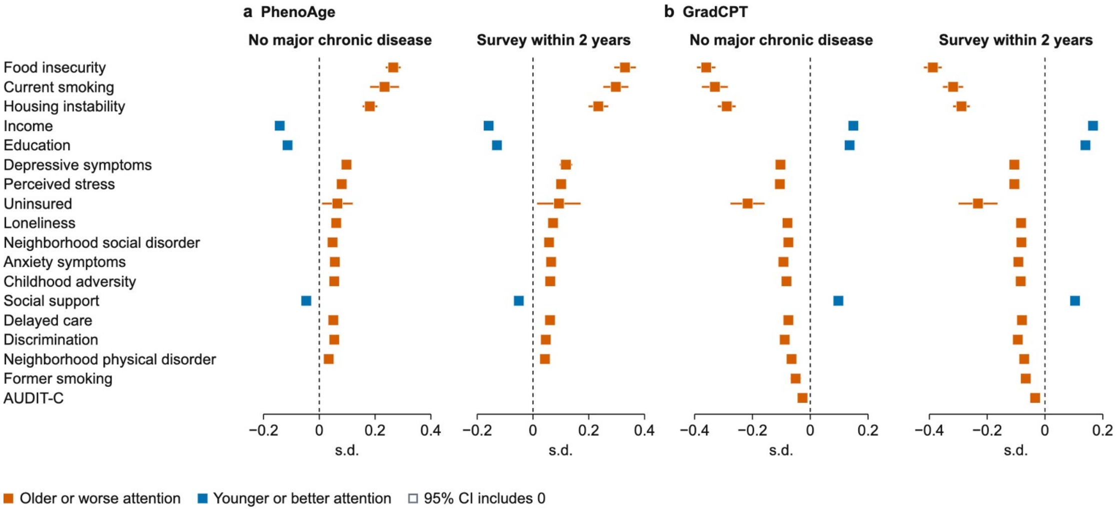


**c Robustness checklist**

| | Confirmed in held-out region | No major chronic disease | Survey within 2 years | Women | Men | All exposures together | Robust overall |
|---|---|---|---|---|---|---|---|
| Food insecurity | ● | ● | ● | ● | ● | ● | ● |
| Current smoking | ● | ● | ● | ● | ● | ● | ● |
| Housing instability | ● | ● | ● | ● | ● | ○ | ○ |
| Income | ● | ● | ● | ● | ● | ● | ● |
| Education | ● | ● | ● | ● | ● | ● | ● |
| Depressive symptoms | ● | ● | ● | ● | ● | ● | ● |
| Perceived stress | ● | ● | ● | ● | ● | ● | ● |
| Uninsured | ○ | ● | ● | ● | ○ | ○ | ○ |
| Loneliness | ● | ● | ● | ● | ● | ● | ● |
| Neighborhood social disorder | ● | ● | ● | ● | ● | ● | ● |
| Anxiety symptoms | ● | ● | ● | ● | ● | ○ | ○ |
| Childhood adversity | ● | ● | ● | ● | ● | ● | ● |
| Social support | ● | ● | ● | ● | ● | ○ | ○ |
| Delayed care | ● | ● | ● | ● | ● | ● | ● |
| Discrimination | ● | ● | ● | ● | ● | ● | ● |
| Neighborhood physical disorder | ● | ● | ● | ● | ● | ○ | ○ |

● Held ○ Did not hold

**a**,**b**, Estimates for PhenoAge (**a**) and GradCPT (**b**) in people without major chronic disease and in people whose survey was completed within two years of the blood draw or test. Filled, 95% CI excludes 0. **c**, Robustness rule by exposure for PhenoAge: held-out confirmation, CI excluding 0 without major chronic disease, survey within two years of the blood draw, women, men and the same sign in the joint model (**Fig. 3d**). Robust overall: held-out confirmation, no chronic disease and joint-model sign all met. Filled, held; open, did not hold. Estimates for women, men and the joint model are in **Supplementary Table 9**.

**Extended Data Fig. 7 |** *Olink clocks in detail.*

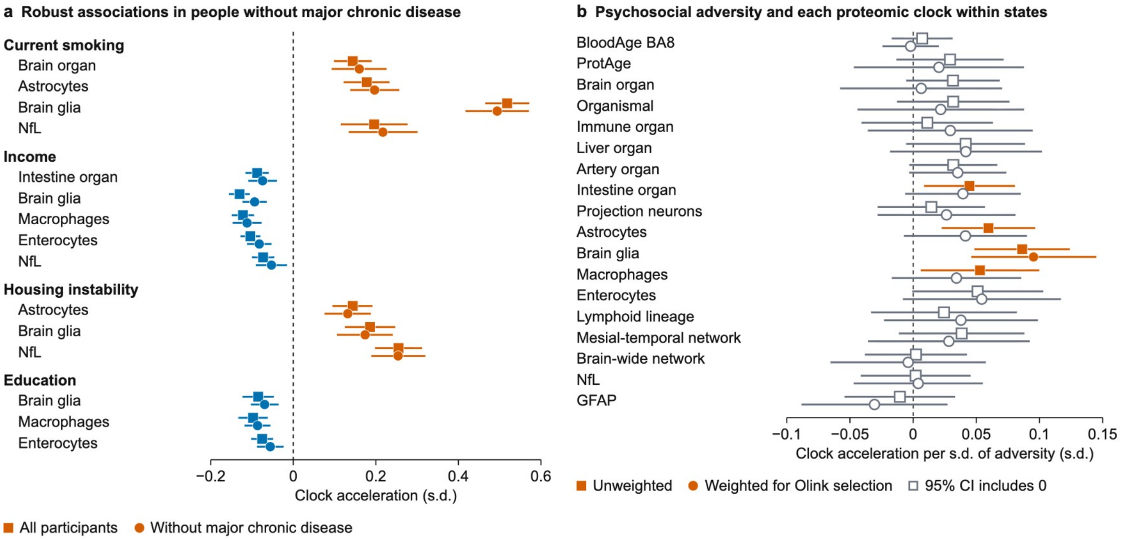



**a**, The 15 robust Olink associations in all participants (squares) and in people without major chronic disease (circles; about 5,400 for the cell ages). **b**, Psychosocial adversity and each Olink clock within states, unweighted (squares) and with selection weights for the Olink subset (circles). Filled, 95% CI excludes 0 (vermillion, older; blue, younger).

**Extended Data Fig. 8 |** *Negative-control outcomes and incident disease (secondary analysis).*

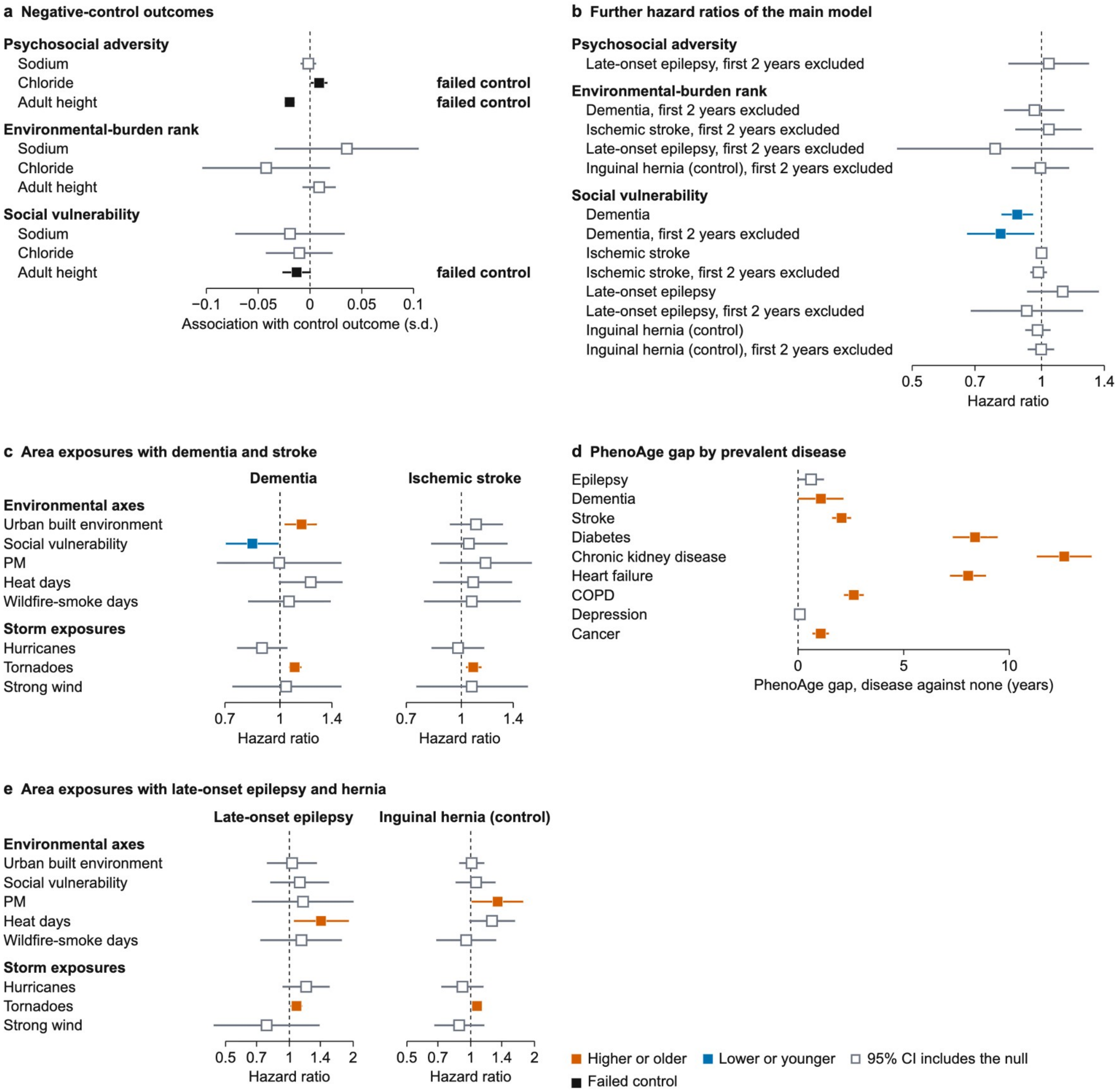


**a**, Negative-control outcomes (serum sodium, chloride and adult height; rank-normal) for psychosocial adversity, the environmental-burden rank and social vulnerability in the main model. Black, control fails (bootstrap $P < 0.05$); open, control passes. **b**, The remaining hazard ratios of the main model with entry at enrollment: adversity and late-onset epilepsy with the first two years excluded, the environmental-burden rank with this lag, and social vulnerability with and without it. Filled, 95% CI excludes 1. **c**, Hazard ratios per IQR of each axis and storm exposure for dementia and ischemic stroke, within states. **d**, PhenoAge acceleration gap (years, disease vs not, within states) by prevalent disease. These gaps are largely built into PhenoAge, which contains creatinine and glucose; descriptive. Filled, 95% CI excludes 0. **e**, As **c**, for late-onset epilepsy and inguinal hernia (negative-control outcome). In **c** and **e**, intervals and fills use standard errors clustered by cell (liberal). Vermillion, higher hazard or older; blue, lower hazard or younger. Estimates in **Supplementary Tables 8, 14 and 15**.

**Extended Data Fig. 9 |** *Effect modification.*

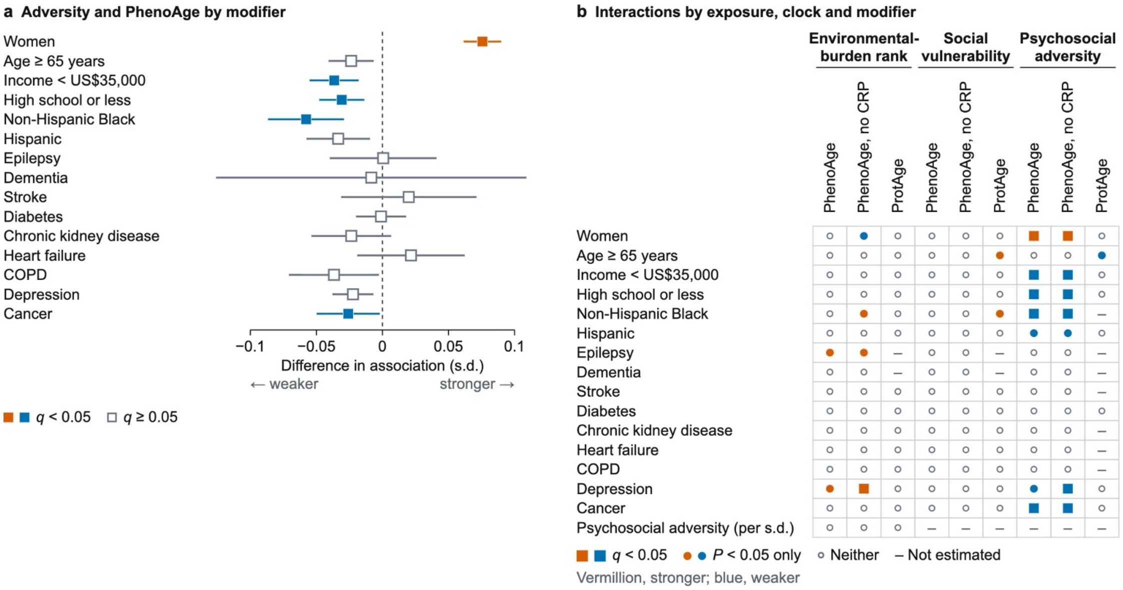


**a**, Interaction of psychosocial adversity with each modifier on PhenoAge (additional s.d. per s.d. in the subgroup). Filled, Benjamini–Hochberg $q < 0.05$. **b**, Interactions of the environmental-burden rank, social vulnerability and psychosocial adversity with each modifier, for PhenoAge, PhenoAge without the C-reactive protein term and ProtAge (additional s.d. per s.d. in the subgroup). The last row is the interaction between burden and psychosocial adversity. Squares, Benjamini–Hochberg $q < 0.05$ within clock; filled circles, $P < 0.05$ only; vermillion, stronger; blue, weaker; dashes, not estimated because fewer than 200 people were on one side.

**Extended Data Fig. 10 |** *Prediction scores against a simple benchmark.*

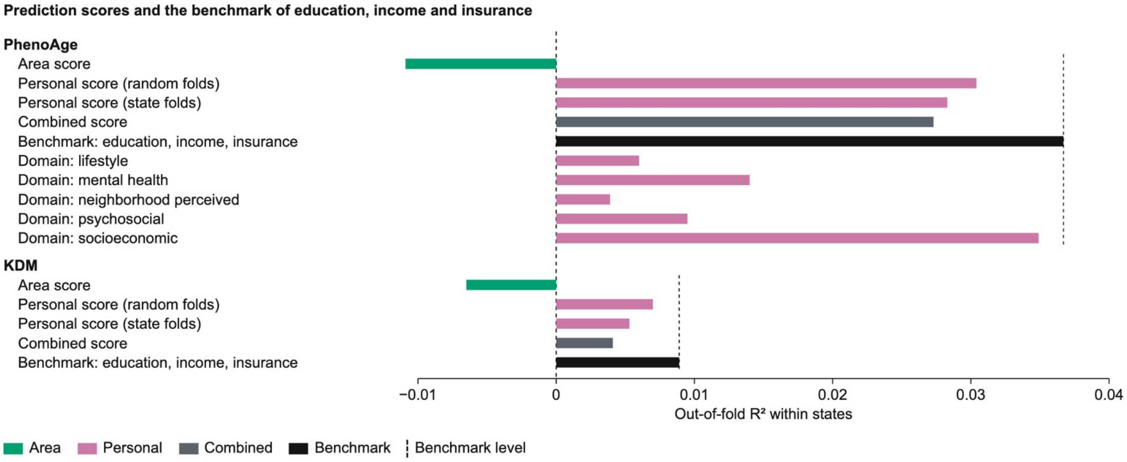


Out-of-fold within-state $R^2$ of cross-fitted elastic-net polyexposure scores for PhenoAge and KDM: the area score (green), personal scores trained with random or state folds and single-domain personal scores (pink), the combined score (gray) and the benchmark of education, income and insurance (black; dashed line). n = 7,980 (PhenoAge) and 7,660 (KDM); scores in **Supplementary Table 17**.

### Supplementary Information

#### Personal adversity, not area environment, tracks biological aging across the United States


*Kai Michael Schubert, Miranda Stattmann, Katharina Schuler, Carolina Ferreira-Atuesta, Maria Pagiantza, Peter Westarp, Anton Schmick, Luisa Delazer, Nicholas Fearns, Matthias J. Koepp, Marian Galovic*


This supplementary material has been provided by the authors to give readers additional information about their work.


Supplementary Note 1. Analysis plan, extensions, corrections and deviations
Supplementary Note 2. Disclosure control
Supplementary Fig. 1. Timing, what the comparison within states removes, and the scale and resolution of the area results
Supplementary Fig. 2. Resolution of the linkage in public census-tract data, and what the design can detect
Supplementary Tables 1–38 (Excel workbook)

### Supplementary Note 1. Analysis plan, extensions, corrections and deviations

**Plan and extensions.** The analysis plan was written and frozen before any outcome was examined (MD5 a99a2fb5f2ba522c4d82531142e1b6be). It specified within-state comparisons as the primary analysis. It was extended five times; each extension was written down and frozen before it was run, and an analysis could not start unless the checksum of its frozen document matched:

| Extension | Content | MD5 |
| --- | --- | --- |
| 1 | Personal exposome with replication, area composites, equivalence tests, variance partition, mixtures, decomposition | a3177a4192b430b1861e885b14a0946c |
| 2 | Timing of the surveys, marker-held clocks, what the state fixed effects remove, identifying variation, scale and resolution | 558a1fc517208eabcd3132a233dc512a |
| 3 | Health-care organization and nationwide models with state-level factors | 8778722d9f117aee740e0289d619aa65 |
| 4 | Every main result in the nationwide model | 443751d9dae9efb0b1965beabcd0bedc |
| 5 | Post hoc, after co-author review: psychosocial adversity and dementia with lags of up to four years | 9c8999c57744b7ddb3bef54559f9a460 |

The nationwide model of extensions 3 and 4 is reported as the main analysis and the within-state analysis as secondary (Methods). All analyses used the same enclave frames (MD5 72640aac1d3d56cc43e104fa641e9d85) and were run between 19 November and 3 December 2026.

**Corrections before the final analyses** (code only; no plan was changed). First, disease flags were missing for the Olink and cognition frames; they were rebuilt from the diagnosis records with the plan’s rule (first code on or before the reference date). With them, the no-disease subsample of the Olink frame fell from about 7,300 to about 5,400, and all 15 Olink associations that met the robustness rule continued to meet it. Second, reverse-causation checks were added for the cognitive outcomes. Third, two mixtures and one variance-partition variant that had not been estimated were restored; components with at most four distinct values now use their own levels, and the ProtAge variance partition is reported as not estimated (630 complete cases, below the pre-set minimum of 2,000). Fourth, the individual and combined polyexposure scores now share one sample, so that no small count can be revealed by subtraction. Fifth, text labels that the disclosure guard had exported as missing are now kept. A calendar year that occurred only in the scoring half of one random split was excluded from scoring. Unchanged analyses reproduced every earlier estimate exactly.

**Deviations.** Spatial+ adjustment and Moran’s I were pre-specified but not run, because neither an H3 library nor cell centroids were available in the enclave; fixed effects for H3 parent cells and simulated exposures were used instead. Medicaid expansion was not added as a state-level factor, because no state policy file was brought into the enclave. Hazard ratios at a lag of five years were withheld because too few participants remained. A positive control based on elevation and hemoglobin was not run, because the linkage has no elevation layer; the cell means of personal exposures served as the positive control instead. The $\psi$ of the lifestyle and socioeconomic mixture is uninformative, because education and income point in the opposite direction to food insecurity and AUDIT-C; its component weights are reported instead.

**Pre-specified interpretations and their outcomes.**

- *Incident outcomes.* The adversity association with a disease was to stand if the hazard ratio and its ratio to the hernia hazard ratio both had a 95% CI above 1: met for dementia and ischemic stroke, not for late-onset epilepsy.
- *Longer lags (post hoc).* The dementia association with follow-up from the survey was to be read at a lag of three years, with four years and follow-up from enrollment as support. It held if the hazard ratio had a 95% CI above 1 and the hernia CI included 1. The three-year lag from the survey could not be estimated (20 or fewer events remained); from enrollment, the association held at three and four years (**Supplementary Table 12**).
- *Acute-phase markers.* Overlap was to be judged unlikely if at least four of six core exposures kept an interval excluding zero with three markers held: six of six.
- *Few states.* An estimate identified by fewer than ten effective states was to be reported as resting on few states: all seven area exposures within states.
- *Positive control.* The grid was to be judged able to detect a contextual signal if at least three of five cell means of personal exposures had an interval excluding zero within states: five of five.
- *Laboratory.* A personal association was robust to the laboratory if, with state and laboratory fixed effects, its 95% CI excluded zero with the same sign and kept at least half of the state-only estimate: met by all seven core exposures for PhenoAge (88–95% kept).
- *Nationwide model.* An area association was to be reported as an exploratory association only if its CI excluded zero, the model passed the negative controls and the interval calibrated on simulated exposures excluded zero. For PhenoAge in the main model this was met by PM (0.033 s.d. per s.d.; 95% CI 0.004–0.063; bootstrap $P = 0.098$); for proteomic and organismal age, only without geographic adjustment.
- *Main model for personal exposures.* An association held if its 95% CI excluded zero with the same sign as the within-state estimate and kept at least half of it: met by all 16 exposures replicated for PhenoAge, all 15 robust

Olink associations and all GradCPT associations. Five of the six exposures independent within states stayed independent; perceived stress did not (0.014; 95% CI −0.005 to 0.034).

- *Area exposures and disease.* An association counted as beyond regional ascertainment only if its hazard ratio CI excluded 1, the hernia CI included 1 and their ratio excluded 1: met by social vulnerability with lower dementia risk, alongside strong-wind frequency (a storm exposure) with a similarly lower risk, and by the urban built environment with lower late-onset epilepsy risk; no other of the 21 pairs.

**Public census-tract data.** The share of exposure variation that the grid captures was examined in public census-tract data (Environmental Justice Index 2022, CDC Social Vulnerability Index 2022, Census Gazetteer) with a planted-effect simulation. This analysis is descriptive and uses no All of Us data (**Supplementary Fig. 2** and **Supplementary Table 20**).

#### Supplementary Note 2. Disclosure control

**Rules of the export script.** Every export passed through an export script with built-in disclosure checks. Counts of 1–20 were suppressed, including exact counts of 20, complements and nested pairs. Other counts were rounded to 10, and estimates to three significant figures. Tables contain no per-cell, per-state or per-date rows. Leverage of single states is reported as a share of the identifying variation, never by name. Counts for the survey-anchored Cox models are given once per outcome, so that no difference between rows gives the number of events in a time window. Labels of health-care sources were never exported.

**Scans.** Each exported file was scanned for protected values, for differences between rows that could reveal a protected count, and for degrees of freedom recoverable from confidence intervals; none was found in the files used here.

**“SUPPRESSED”.** The export script prints every missing value as “SUPPRESSED”. In the Supplementary Tables, this most often means “not applicable”: for example, the base row of a variance partition, the q value of a negative-control row, a term that is aliased with the socioeconomic block, or a count shown on the first row of a set only.

### Supplementary Figures

**Supplementary Fig. 1 |** *Timing, what the comparison within states removes, and the scale and resolution of the area results.*

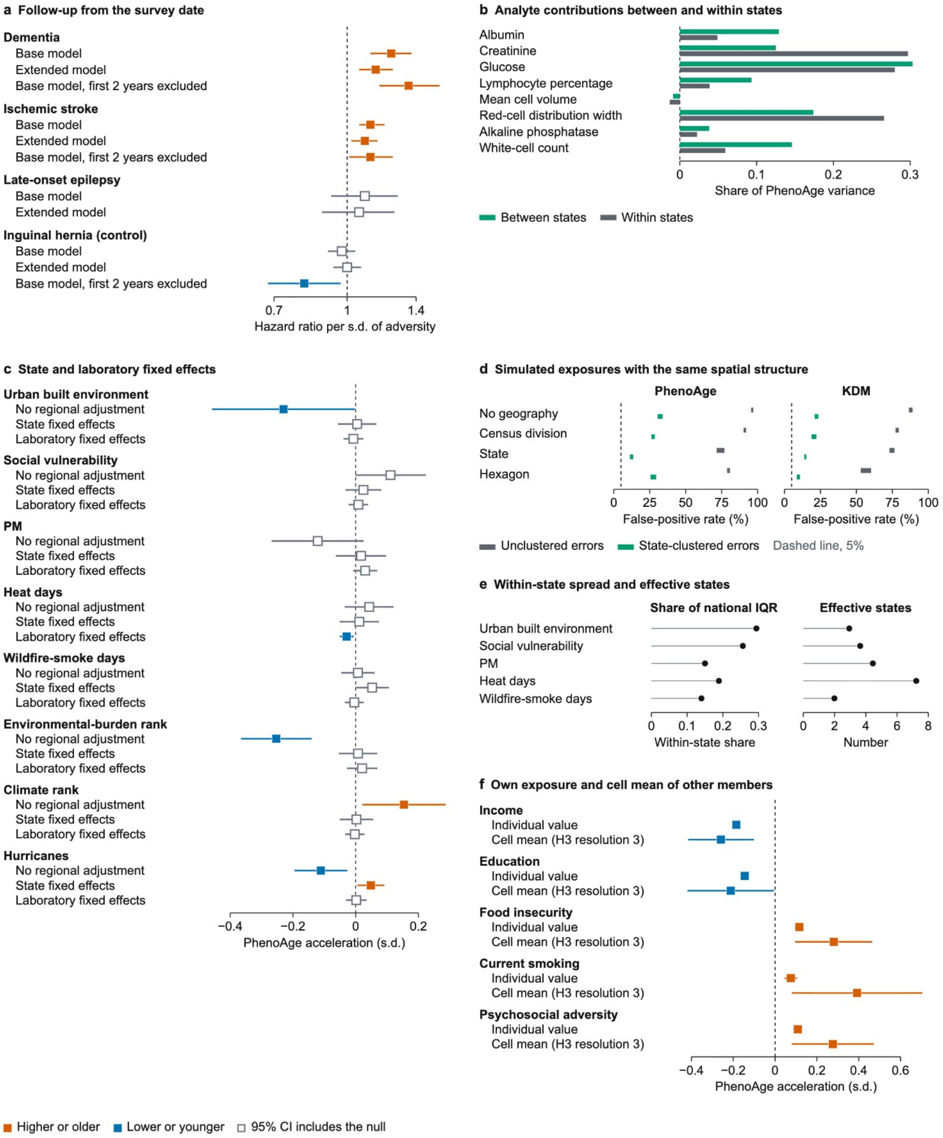



Secondary analyses. Intervals use the larger of the cell- and state-clustered standard errors. **a**, Psychosocial adversity and new disease with follow-up starting at the first social-determinants survey: hazard ratios per s.d. at lag 0 (base and extended model) and lag 2 (base). Cox models on the age scale, baseline hazards stratified by state, standard errors clustered by state. The extended model adds smoking, body-mass index and seven diagnoses at entry. Hernia is the negative-control outcome. Counts in **Supplementary Table 13**. **b**, Contribution of each PhenoAge analyte to the variance of PhenoAge between states (green) and within states (gray), after the base covariates. **c**, Area exposures and hurricane frequency (storm exposure) on rank-normal PhenoAge acceleration, per national s.d., without regional adjustment, with state fixed effects and with fixed effects for the health-care organization that supplied the blood tests (laboratory fixed effects). **d**, Share of 400 simulated cell-level exposures per area measure, with the same spatial variance structure as the real exposure and no effect, that gave $|t| > 1.96$ (false-positive rate), with unclustered (gray) and state-clustered (green) standard errors. Rows give the geographic adjustment: none, or fixed effects for Census division, state or H3 resolution-2 hexagon. Each bar spans the range over the seven area exposures (from the exported shares). Dashed line, nominal 5%. **e**, Interquartile range of the five environmental axes within states as a share of the national interquartile range (derived from **Supplementary Table 1**), with the effective number of states identifying each within-state estimate (inverse Herfindahl index of the squared residual exposure). **f**, Personal exposures on PhenoAge within states: the participant’s own value and the mean of the other cohort members in the same grid cell (H3 resolution 3; cells with at least 30 informative participants), each fitted alone. In **a**, **c** and **f**, filled markers have a 95% CI that excludes the null (vermillion, higher hazard or older; blue, lower hazard or younger). $n = 165{,}240$ for PhenoAge (b–e); in f, 161,110–162,820 for the cell means and 79,170–162,780 for the participants’ own values. Cox samples in **Supplementary Table 13**. Source data accompany the figure.

**Supplementary Fig. 2 |** *Resolution of the linkage in public census-tract data, and what the design can detect.*

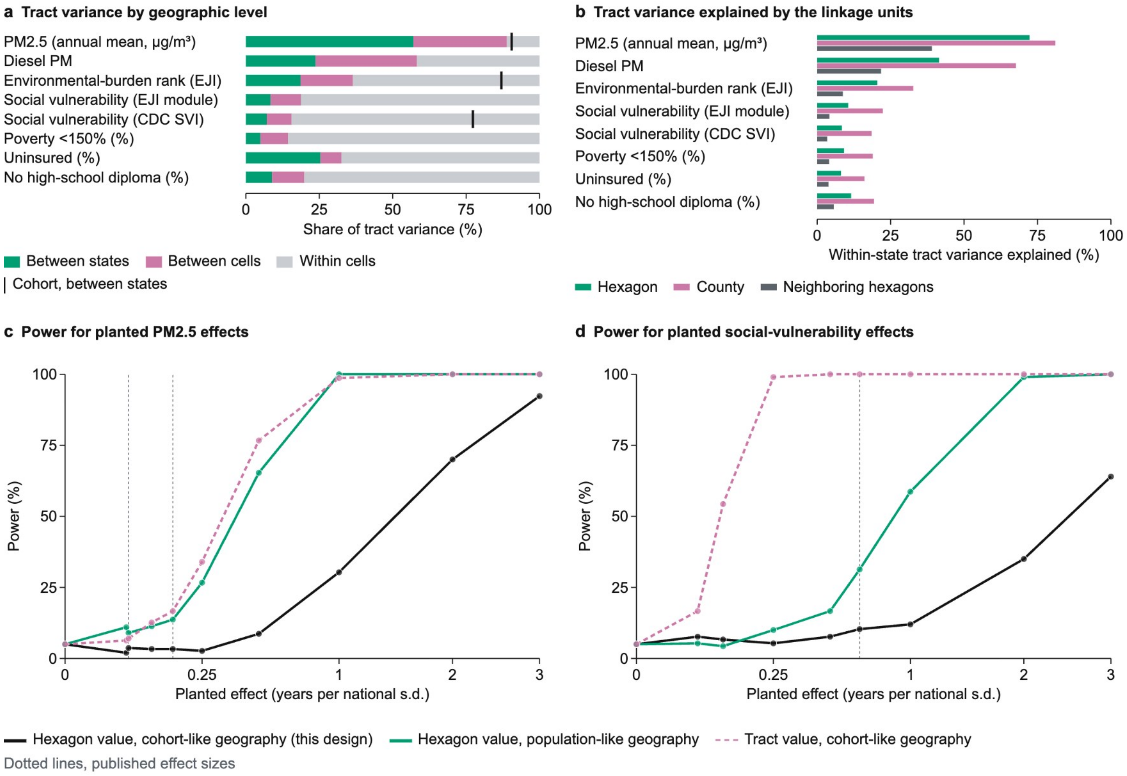


Public data only (Environmental Justice Index 2022, 71,700–71,900 tracts; CDC Social Vulnerability Index 2022, 82,500–82,700 tracts; 50 states and the District of Columbia). Tracts were placed in H3 resolution-3 cells by their internal point and weighted by population. Descriptive; not part of a frozen plan. **a**, Share of the variance of each tract-level indicator between states (green), between cells within states (pink) and between tracts inside a cell (light gray). Black ticks, share between states of the matching CHEL exposure in the All of Us clock cohort (**Supplementary Table 1**). **b**, Share of the within-state variance of a resident’s tract value explained by the value of the hexagon (green; as in CHEL), the county (pink) and the group of up to seven neighboring hexagons (H3 resolution 2; gray). **c**,**d**, Power to detect a tract-level effect planted in a simulated PhenoAge outcome with the variance structure of the clock cohort (s.d. 12.3 years; 4.8% between states, 1.2% between cells within states; 165,240 simulated participants), analyzed with state fixed effects and state-clustered standard errors. Black, exposure measured as the hexagon value with participants concentrated in the two most populous cells of each state (cohort-like geography); green, hexagon value with participants placed in proportion to the population; pink dashed, true tract value with cohort-like geography. Power adjusted to a 5% false-positive rate under no effect; 300 replicates per point; x axis on a square-root scale. Dotted lines mark published effects converted to years per national s.d.: PM2.5 0.033 and 0.095 years per $\mu g/m^3$ (UK Biobank), social vulnerability 0.23 years per decile (single health system). Source data accompany the figure.

### Supplementary Tables (Excel workbook)

The workbook opens with a contents sheet; each table states its source export. Tables are numbered in the order in which the manuscript first cites them.

1. Variance of exposures and clocks between Census divisions, states and cells

2. What the state fixed effects remove: analyte split of the PhenoAge variance, decomposition by state-level blocks and by health-care source, hybrid model

3. Nationwide models: state-level factors, estimates for PhenoAge, KDM, proteomic and organismal age by specification, negative-control outcomes, admissibility, identifying variation, simulated exposures, pre-specified interpretations and stage status of the run

4. Area composites and psychosocial adversity: all clocks, specifications, scales and equivalence tests

5. Primary and secondary estimates: five axes and storm exposures by clock, outcome and specification

6. Geography by adjustment grid, admissibility of each rung, negative-control outcomes by rung and within-between model

7. Personal-exposome ExWAS: all clocks, adjustments and samples (discovery, replication, held-out West)

8. Personal exposures and the psychosocial adversity index in the main model (state-level factors and health-care-organization fixed effects; Olink and attention with state-level factors only), with and without the socioeconomic block, against state fixed effects on the same sample; joint model; negative-control outcomes; state-level factors and stage status of the run

9. Checks on replicated personal exposures (disease restriction, timing, sex, interaction, mutual adjustment)

10. Personal exposures: PhenoAge components, marker-held clocks, joint models, variance inflation and negative-control outcomes

11. Incident outcomes in the main model (baseline hazards by health-care organization, state-level factors) and with state strata: psychosocial adversity, seven area exposures and three storm exposures; comparison with the hernia control and pre-specified interpretations

12. Psychosocial adversity and incident dementia, ischemic stroke and inguinal hernia with follow-up from the survey or from enrollment, excluding the first 0-4 years (post hoc): hazard ratios in the main model and with state strata, comparison with the hernia control, pre-specified interpretations and percentiles of follow-up time

13. Incident outcomes with follow-up from the survey date (Cox) and comparison with the hernia control

14. Incident outcomes (Cox) for the burden rank, social vulnerability and psychosocial adversity

15. Incident outcomes (Cox) for the five axes and storm exposures

16. Variance partition (held-out $R^2$)

17. Polyexposure scores and mean elastic-net coefficients

18. Decomposition of gaps in PhenoAge acceleration (place vs person; full clock cohort)

19. Quantile g-computation mixtures

20. Public census-tract data (EJI 2022, CDC SVI 2022; no All of Us data): variance partition of tract-level indicators, within-state variance explained by hexagon, county and parent values, simulated cohort geometry, 80%-detectable effects and power to detect planted effects

21. PhenoAge acceleration gaps by prevalent disease and axis × disease interactions

22. Correlations between clock accelerations

23. Diagnosis code lists and rules for the incident outcomes

24. Area principal components: variance explained and loadings (raw and within-state)

25. Personal exposures with state, health-care source, and state and source fixed effects; incident outcomes with baseline hazards stratified by state or by source, and comparison with the hernia control

26. Pre-specified clock panel and descriptive scan: estimates and verdicts

27. Single-indicator scan (34 CHEL indicators)

28. Quantile regression of raw PhenoAge (median and 90th percentile)

29. Vibration of effects over 256 adjustment sets

30. Leave-one-state-out and leave-one-division-out estimates

31. Exposure contrast within states and nationally; within-state estimates re-expressed per national s.d. and IQR; standard errors by geographic adjustment. DERIVED from Supplementary Tables 1 and 4 by rescaling (no new estimation)

32. Identifying variation (effective number of states, leverage, leave-one-state-out, jackknife) and shape of the exposure-response relation

33. Simulated exposures with the same spatial structure (placebo), prediction from area indicators under grouped folds, and unclustered emulation

34. Resolution: cell means of personal exposures, concordance of area indicators with own attributes, coarsening, ZIP3 deprivation variance

35. Covariate sensitivity, timing restriction, signs across the 256 adjustment sets, and stage status of the run

36. Olink global (Simes) tests

37. Effect modification

38. Participant characteristics of every analytic sample
